# Development of a quadruple-plasmid luciferase assay system for functional evaluation of FEVR-associated Norrin/β-catenin signaling variants

**DOI:** 10.64898/2026.12.17.26370826

**Authors:** Kazuma Oku, Hiroto Izumi, Yoshihisa Fujino, Hiroyuki Kondo

**Affiliations:** Department of Ophthalmology, University of Occupational and Environmental Health, Japan, Kitakyushu, Japan; Department of Occupational pneumology, University of Occupational and Environmental Health, Japan, Kitakyushu, Japan; Department of Environmental Epidemiology, University of Occupational and Environmental Health, Kitakyushu, Japan

## Abstract

**Purpose:** To develop and validate a quadruple-plasmid luciferase assay (QPLA) for functional evaluation of Norrin/β-catenin signaling variants associated with familial exudative vitreoretinopathy (FEVR).

**Methods:** QPLA was established by linking *NDP*, *FZD4*, *LRP5*, and *TSPAN12* within a single expression plasmid. Fifty-seven variants identified in patients with FEVR and related disorders were evaluated in stable TCF-LEF-Nluc reporter cells and classified based on independent genetic and population evidence. Receiver operating characteristic (ROC) analysis compared reference disease-associated and population-associated variants. QPLA was compared with seven *in silico* prediction tools and, for 12 variants, with a four-independent-plasmid co-transfection system. Effects of *TSPAN12* on variant activity were also evaluated.

**Results:** QPLA showed high reproducibility across three independent experiments. Reference disease-associated variants generally showed reduced activity compared with population-associated reference variants. QPLA discriminated these groups with an AUC of 0.969 (95% CI, 0.924–1.000), with 92.9% sensitivity and 100% specificity. QPLA showed higher AUCs than all seven *in silico* prediction tools. Parallel analysis of 12 variants showed strong concordance between QPLA and the independent-plasmid system (Pearson r = 0.936; Lin’s concordance correlation coefficient = 0.912), although quantitative differences occurred. Removal of *TSPAN12* significantly reduced reporter activity across 22 variants, with variant-dependent effects.

**Conclusions:** QPLA provides a reproducible platform for systematic functional evaluation of Norrin/β-catenin signaling variants. Assay-dependent effects indicate that results should be interpreted together with genetic and population evidence.

**Translational Relevance:** QPLA may provide complementary functional evidence for interpreting FEVR-associated variants and support genetic diagnosis and counseling.

## INTRODUCTION

Familial exudative vitreoretinopathy (FEVR; MIM 133780) is an inherited retinal disorder characterized by abnormal retinal vascular development. ^1^ Proliferative change secondary to retinal ischemia can lead to retinal detachment and visual impairment. FEVR is genetically heterogeneous, and the representative causative genes include the Norrin/β-catenin signaling pathway genes *NDP*, *FZD4*, *LRP5*, and *TSPAN12*. ^2,3^ Norrin is the protein product of the *NDP* gene. The protein products of these genes form a complex on the membrane of retinal vascular endothelial cells, stabilizing β-catenin and promoting its nuclear translocation, thereby activating transcription of target genes. ^4^ Variants in any of these four genes disrupt signaling and account for approximately 50% of FEVR cases. ^5^

According to the HGMD professional database, more than 1,000 variants across these four genes have been reported when related disorders are included (2024.1 version, https://portal.biobase-international.com/hgmd/pro/star/php). Truncating variants, such as nonsense and frameshift variants, are considered pathogenic through loss-of-function mechanisms. In contrast, missense variants account for approximately 60% of all reported variants, but some are also observed in the general population, making pathogenicity assessment often challenging. ^3^

Therefore, luciferase assays using the Super TOP-FLASH system have been employed to functionally evaluate individual missense variants. ^6,7^ In this system, a TCF/LEF-dependent luciferase reporter and Norrin/β-catenin signaling-related genes are introduced *ex vivo* into HEK293 cells, and transcriptional activity is quantitatively assessed. Xu et al. initially evaluated *NDP*, *FZD4*, and *LRP5*, and subsequent studies have expanded the analysis to all four genes including *TSPAN12*. ^8,9^

However, in conventional Super TOP-FLASH assays, each gene is introduced as a separate expression plasmid, and differences in transfection molar ratios may contribute to variability in transcriptional activity measurements. ^6,7,10,11^ Therefore, in the present study, we developed a quadruple-plasmid luciferase assay system (QPLA), in which the four genes were linked within a single plasmid, enabling fixed DNA-level stoichiometry of the four signaling components. Using QPLA, we evaluated 57 variants identified in Japanese patients with FEVR and related disorders. The variants were classified into three groups on the basis of genetic and population evidence independent of the QPLA results: reference disease-associated variants, variants with uncertain disease association, and population-associated reference variants. The discriminatory performance of QPLA was evaluated by comparing the reference disease-associated and population-associated groups, while variants with uncertain disease association were excluded from the primary analysis.

## METHODS

### Variant selection in the Norrin/β-catenin signaling pathway genes

Among variants in the four genes *NDP*, *FZD4*, *TSPAN12*, and *LRP5* identified in Japanese patients with FEVR and related retinal disorders, 57 variants were selected for functional analysis (**Table S1**). ^3^ Variants were classified into three groups based on genetic and population evidence independent of the QPLA results. Allele frequencies (AFs) in the Japanese population were obtained from the updated ToMMo 54KJPN database and HGVD v3.1.^12,13^ Given its substantially larger sample size, ToMMo 54KJPN was used as the primary reference for AF-based variant classification, whereas HGVD v3.1 served as a supplementary reference.

Group A included variants with AF ≤0.0001 and independent genetic evidence supporting disease association. This evidence comprised at least one of the following: (1) classification as pathogenic or likely pathogenic in ClinVar (https://www.ncbi.nlm.nih.gov/clinvar/); (2) segregation or allelic evidence meeting PP1 or PM3, respectively, according to the American College of Medical Genetics and Genomics and the Association for Molecular Pathology (ACMG/AMP) framework ^14^ in our cohort ^3^; or (3) detection in multiple unrelated affected families in our cohort ^3^ (n = 25, *NDP*:p.R38C, p.K54N, p.R115L; *FZD4*: p.Y58C, p.M105V, p.I114T, p.G488D; *LRP5*: p.R41W, p.K121R, p.L145F, p.C321R, p.D424N, p.E441K, p.R444C, p.L445F, p.A522T, p.T535M, p.G630S, p.E743K, p.E1293K, p.C1348R; *TSPAN12*: p.P65L, p.D127_M128dup, p.R134S, p.L245P).

Group B, variants with uncertain disease association may include both disease-associated and non-disease-associated variants (n = 21, *NDP*: p.I18K, p.C65Y, p.R97P, p.C126G; *FZD4*: p.G89C, p.N144H, p.Y211H, p.W226C; *LRP5*: p.L20del, p.E341K, p.P382L, p.N665S, p.R752W, p.T798A, p.R1219H, p.P1375L, p.R1409C, p.A1452T, p.S1485_S1488del, *TSPAN12*: p.E52Q, p.G78R).

Group C consisted of variants observed in the general Japanese population at an AF ≥0.001 and used as reference variants for comparison (n = 11, *NDP*: p.G20R; *FZD4*: p.H69Y, p.R127H, p.G530E; *LRP5*: p.L20dup, p.T662I, p.N1121D, p.H1383P, p.T1540M, p.C1548F; *TSPAN12*: p.V162I).

Because of their uncertain disease association, Group B variants were excluded from the primary receiver operating characteristic (ROC) analysis and were not used as either positive or negative reference variants.

For each variant, scores were obtained from seven *in silico* prediction programs: GERP++, SIFT, PolyPhen-2, M-CAP, REVEL, CADD and AlphaMissense ^15–21^ (**Table S1**).

### Cell culture

Human embryonic kidney 293TN (HEK293TN) cells (System Biosciences, Palo Alto, CA, USA) were maintained in Dulbecco’s modified Eagle’s medium (DMEM; Thermo Fisher Scientific, Waltham, MA, USA) supplemented with 10% heat-inactivated fetal bovine serum (FBS; Gibco, Thermo Fisher Scientific) and 1% penicillin/streptomycin (Nacalai Tesque, Kyoto, Japan). Cells were cultured at 37 °C in a humidified atmosphere containing 5% CO₂.

### Construction of the Wnt/β-catenin reporter vector

A Wnt/β-catenin–responsive nanoluciferase reporter was generated by inserting a TCF/LEF response element (TCF-LEF-RE) upstream of a minimal promoter driving NanoLuc® luciferase (Nluc). The TCF-LEF-RE fragment was obtained from pGL4.49 [luc2P/TCF-LEF RE/Hygro] Vector (Cat. E4611; Promega, Madison, WI, USA), and the Nluc coding sequence was derived from pNL1.1 (Standard) (Accession JQ437370; Promega). The TCF-LEF-RE–Nluc cassette was cloned into the lentiviral backbone pCDH-Green-T2A-Puromycin (System Biosciences, Palo Alto, CA, USA), which co-expresses GFP and a puromycin resistance gene through a self-cleaving T2A sequence (pCDH-Green-T2A-Puromycin–TCF-LEF-RE-Nluc).

All constructs were sequence-verified prior to virus production.

### Production of non-replicating lentivirus

Third-generation, non-replicating lentiviral particles were produced in HEK293TN cells by co-transfecting the transfer plasmid (pCDH-Green-T2A-Puromycin–TCF-LEF-RE-Nluc) with the packaging plasmid mix pPACKH1 (pPACKH1-GAG, pPACKH1-REV, and pVSV-G; System Biosciences, Palo Alto, CA, USA). Transfection was performed using X-tremeGENE™ 9 DNA Transfection Reagent (Roche Diagnostics, Mannheim, Germany) according to the manufacturer’s protocol. At 48–72 h post-transfection, viral supernatants were collected and directly filtered through a 0.45-µm membrane. Cells exhibited morphological changes typical of virus production but remained adherent. The clarified viral preparations were used immediately for transduction without storage.

### Lentiviral transduction and selection of stable HEK293TN reporter cells

Fresh HEK293TN cells were transduced with the TCF-LEF-RE-Nluc lentivirus in complete medium without polybrene. At 48 h post-transduction, cells were selected with puromycin (10 µg/mL) for 7 days. After selection, all visible cells exhibited GFP fluorescence, confirming stable integration of the reporter construct. The puromycin-resistant, GFP-positive population was expanded and maintained for subsequent assays. The sequence specificity of the stable TCF/LEF-Nluc reporter was additionally validated using matched FOP-like mutant-response-element and minimal-promoter control reporter cell populations, as described in the Supplementary Methods (**Figure S1**).

### Construction of the NDP/TSPAN12/FZD4/LRP5 (NTFL)-cassette plasmid

To construct a multi-expression vector termed the NTFL-cassette plasmid, four human cDNAs—*NDP*, *TSPAN12*, *FZD4*, and *LRP5*—were sequentially assembled in a single plasmid. Human *NDP*, *FZD4*, and *LRP5* cDNAs were kindly provided by Dr Nathans. ^7^ The *TSPAN12* cDNA was amplified using a human breast cDNA library as a template (NCI CGAP Br 18; Invitrogen). Each cDNA was first subcloned into the CMV7 expression vector (a derivative of the pCMV promoter system).

The region spanning the CMV promoter 7 to the BGH poly(A) signal was amplified by PCR and inserted into the pGEM®-T Easy Vector (Promega, Madison, WI, USA).

CMV-NDP-pA (CMVpromoter7–NDP–BGHpoly(A))

CMV-TSPAN12-pA (CMVpromoter7–TSPAN12–BGHpoly(A))

CMV-FZD4-pA (CMVpromoter7–FZD4–BGHpoly(A))

CMV-LRP5-pA (CMVpromoter7–LRP5–BGHpoly(A))

Sequence analysis confirmed full agreement of the coding regions with the reference entries *NDP* (NM_000266) and *TSPAN12* (NM_012338). For *FZD4* (NM_012193), a single missense mutation was detected and subsequently corrected by the PrimeSTAR Mutagenesis Basal Kit (Takara Bio, Shiga, Japan). For *LRP5* (NM_002335), an amino acid deletion and two silent nucleotide substitutions were detected; the deletion was corrected by PrimeSTAR Mutagenesis Basal Kit, while the silent substitutions were not. Each CMVpromoter7–gene–BGHpoly(A) cassette was ligated into a modified pcDNA3-Fluc vector (hygromycin resistance gene replaced by firefly luciferase, Fluc of pGL4.15_luc2P_Hygro) to generate the NTFL-cassette plasmid. This construct simultaneously expresses NDP, TSPAN12, FZD4, LRP5, and Fluc, the latter serving as an internal control (**Figure 1**).

**Figure 1.**
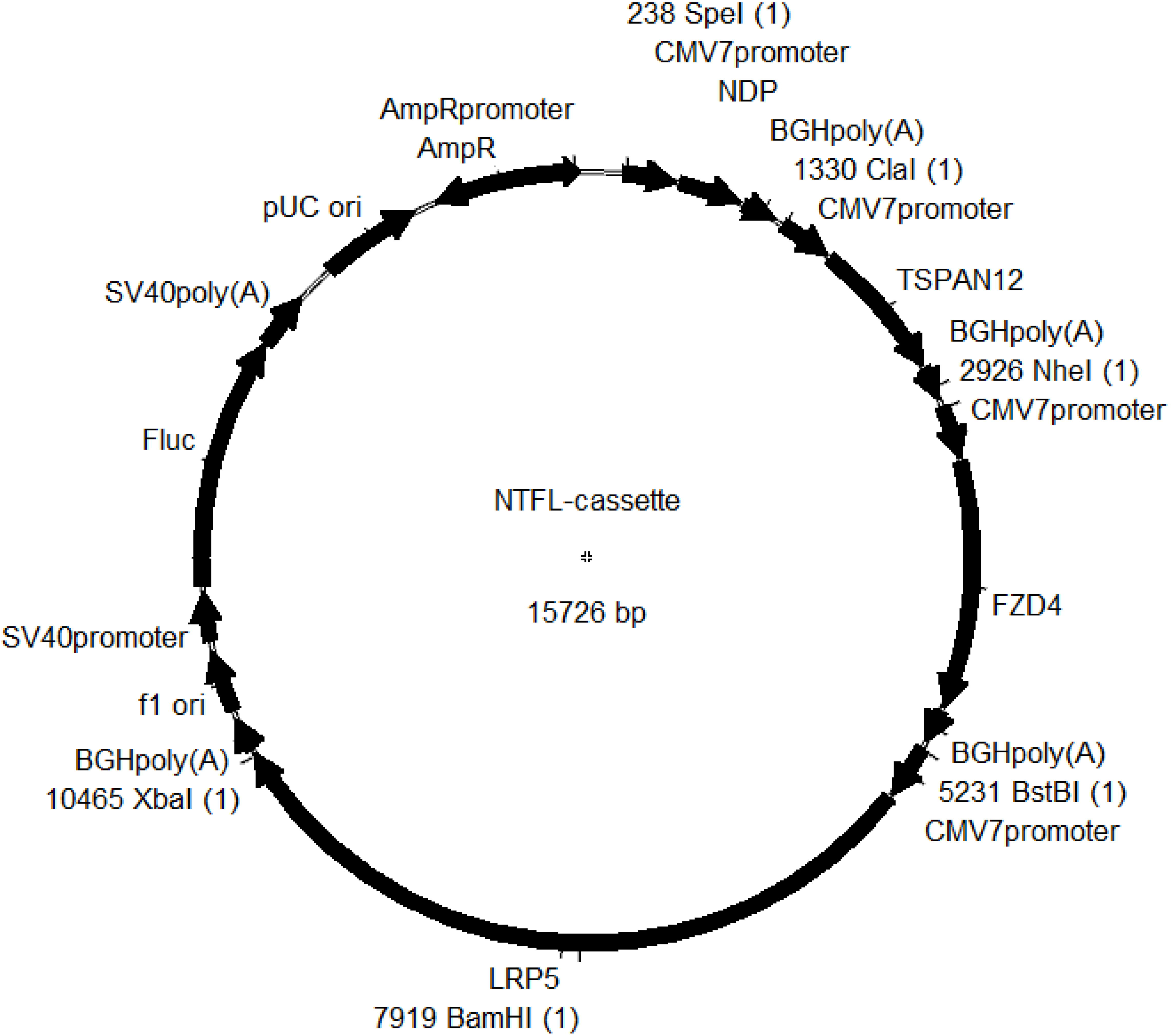
Construct of the NDP/TSPAN12/FZD4/LRP5 (NTFL)-cassette plasmid. Numbers indicate cleavage sites of restriction enzymes. CMV7, Cytomegalovirus 7; BGH, Bovine growth hormone; ori, origin; SV40, Simian vacuolating virus 40; Fluc, Firefly luciferase; poly(A), polyadenylation; pUC, pUC18/pUC19 type vector; Amp R promoter, Promoter for ampicillin resistance;

### Mutagenesis and verification of NTFL-cassette variants

For generation of mutant constructs, the corresponding CMV-Gene-pA-type plasmids served as templates. Because of its large size, CMV-LRP5-pA was divided into two fragments:

CMVpromoter7–*LRP5* (5′ portion up to the BamHI site), and *LRP5* (from the BamHI site)–BGHpoly(A). Each fragment was independently used as a PCR template for mutagenesis.

Mutations were introduced using specific primer pairs listed in **Table S2**, employing the PrimeSTAR Mutagenesis Basal Kit. Mutation validation was performed by Whole Plasmid Sequencing (PLASMID-EZ; Genewiz, South Plainfield, NJ, USA). Sequencing confirmed both the mutation sites and the integrity of the CMV7 promoter and BGH poly(A) regions. Following validation, the CMVpromoter7–GeneN–BGHpoly(A) region containing the desired mutation was excised using the appropriate restriction enzymes (listed in **Table S3**) and substituted into the corresponding site of the NTFL-cassette plasmid to generate mutant constructs. All restriction enzymes were purchased from Thermo Fisher Scientific (formerly Fermentas, Waltham, MA, USA). For *LRP5*, due to its large size, replacement was performed separately for the 5′ and 3′ halves as required.

### Luciferase reporter assay

HEK293TN TCF-LEF-Nluc reporter cells were seeded in 96-well white plates (Corning, Corning, NY, USA) at 1 × 10 cells/well in 50 μL of culture medium. After 12 h, for each plasmid construct, a transfection mixture was prepared using 1 μg of plasmid DNA, 20 μL of Opti-MEM®, and 2 μL of X-tremeGENE™ 9 DNA Transfection Reagent. After vortexing for 10 s, the mixture was incubated at room temperature for 15 min to allow complex formation. Subsequently, 175 μL of culture medium was added and gently mixed, yielding a final transfection mixture volume of 200 μL.

Based on preliminary optimization experiments comparing fixed transfection mixture volumes of 50, 40, 30, 20, 10, and 5 μL, 10 μL was selected as the standardized transfection condition for subsequent variant analyses (**Figure S2** and **Supplementary Methods**). Accordingly, 10 μL of the transfection mixture was added directly to each well containing 50 μL of culture medium.

After 48 h of incubation, firefly luciferase (Fluc) and NanoLuc (Nluc) activities were measured using the Nano-Glo® Dual-Luciferase® Reporter Assay System. Background luminescence measured in empty wells was subtracted from the corresponding raw luminescence values. TCF/LEF reporter activity was calculated for each well as the Nluc/Fluc ratio.

For comparison of mutant constructs with the corresponding wild-type construct, the mean Nluc/Fluc ratio was normalized by setting the activity of the wild-type construct to 1 and that of the corresponding baseline control to 0. Relative activity was calculated using the following formula:

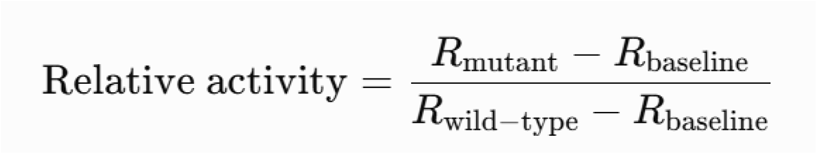

where R represents the mean Nluc/Fluc ratio. When gene-specific deletion constructs were used as baseline controls, normalization was performed separately using the corresponding deletion construct for each gene.

### Assessment of QPLA reproducibility across independent experiments

To assess intra-assay precision and inter-assay reproducibility under the standardized 10-μL transfection condition, all 57 variants were analyzed in three independent transfection experiments performed on separate days. Each construct was measured in four technical replicate wells in each independent experiment. The Nluc/Fluc ratio was calculated for each well. Normalization was performed independently for each plate: the common 4-set-wt control within the plate was set to 1, and the gene-specific baseline construct corresponding to the Gene category was set to 0. The four technical replicate wells were first averaged within each independent experiment to obtain one experiment-level activity value for each variant. The three experiment-level means were then averaged to obtain a single representative activity value for each variant. Technical replicate wells were not treated as independent observations, and the mean of the three independent experiments was used for subsequent variant-level analyses.

### Comparison of QPLA with the four-independent-plasmid system

Twelve representative variants (three each in *NDP*, *TSPAN12*, *FZD4*, and *LRP5*), selected to represent low, intermediate, and relatively preserved QPLA transcriptional activities within each gene, were evaluated using QPLA and the four-independent-plasmid co-transfection system under the standardized 10-μL transfection condition (**Table S4**). In the independent-plasmid system, expression plasmids encoding *NDP*, *TSPAN12*, *FZD4*, and *LRP5* were combined at an equimolar 1:1:1:1 ratio with a separate Fluc plasmid as the internal control. Total DNA mass and solution volume were matched between the two systems using T-easy vector as needed. Each construct was measured in four technical replicate wells, and the mean Nluc/Fluc ratio was used for analysis. Within each gene and assay system, relative activity was normalized to the corresponding wild-type and deletion controls, which were set to 1 and 0, respectively. The 12 paired variant activities were compared using Pearson correlation, Lin’s concordance correlation coefficient (CCC), linear regression, and Bland–Altman analysis; wild-type and deletion controls were excluded from these comparisons because their normalized values were fixed at 1 and 0.

### Assessment of the effect of TSPAN12 on variant-specific transcriptional activity

To assess the effect of *TSPAN12* on variant-specific Norrin/β-catenin signaling, 22 variants (*NDP*, n = 8; *FZD4*, n = 11; *LRP5*, n = 3) were evaluated using linked constructs containing *NDP*, *FZD4*, and *LRP5* with [*TSPAN12* (+)] or without *TSPAN12* [*TSPAN12* (-)] under the standardized 10-μL transfection condition (**Table S5**). Each condition was measured in four technical replicate wells, and the Nluc/Fluc ratio was calculated for each well. Both *TSPAN12* conditions were normalized to the same plate-specific four-gene wild-type (set to 1) and corresponding gene-specific deletion control in the *TSPAN12* (+) condition (set to 0), thereby preserving changes in reporter activity associated with removal of *TSPAN12*. Technical replicates were summarized as mean ± SD.

### Statistical analysis

Intra-assay variability was assessed across four technical replicate wells using the standard deviation (SD) and coefficient of variation (CV). Because CVs become unstable as relative activity approaches zero, CVs were summarized for variants with mean relative activity ≥0.20. Inter-assay reproducibility across the three independent experiments was assessed using pairwise Pearson correlation coefficients and intraclass correlation coefficients (ICCs). ICCs were calculated using two-way single-measure models for both consistency and absolute agreement.

For the *TSPAN12* presence/absence analysis, the mean of four technical replicate wells was used as the activity value for each variant under each condition; technical replicate wells were not treated as independent observations. Paired variant-level activities were compared using paired t-tests and Wilcoxon signed-rank tests, and correlation between *TSPAN12* (+) and *TSPAN12* (-) activities was assessed using Pearson correlation.

ROC analyses were performed with Group A variants as the positive group and Group C variants as the negative group; Group B variants were excluded because of uncertain disease association. For paired ROC comparisons, QPLA activity and SIFT scores were inversely oriented so that higher transformed values corresponded to the disease-associated direction, whereas AlphaMissense, CADD, REVEL, PolyPhen-2, M-CAP, and GERP++ scores were used in their original direction. AUCs with 95% confidence intervals were calculated. The optimal QPLA cutoff was determined on the original relative-activity scale using the Youden index. For each pairwise comparison, analyses were restricted to variants for which both QPLA activity and the corresponding prediction score were available, and both ROC curves were constructed in the same direction before comparison using the paired DeLong test. Two-sided P < 0.05 was considered statistically significant; DeLong P values were not adjusted for multiple comparisons.

## RESULTS

### Validation of TCF/LEF response-element specificity

Sequence specificity of the stable reporter was evaluated using TCF-LEF-RE-Nluc, FOP-like-ctrl-Nluc, and minP-Nluc reporter cell populations. After correction for relative genomic Nluc abundance, QPLA increased the TCF-LEF-RE reporter 965-fold relative to the Fluc2 negative control, whereas the FOP-like and minP reporters were essentially unchanged (1.14-fold and 0.96-fold, respectively; **Figure S1**). Under QPLA stimulation, copy-adjusted Nluc was 90.0-fold higher for TCF-LEF-RE than for FOP-like and 30.4-fold higher than for minP.

### Optimization and reproducibility of the standardized QPLA

Preliminary optimization using fixed transfection mixture volumes of 50, 40, 30, 20, 10, and 5 μL showed increasing reporter output as the transfection mixture volume was reduced (**Figure S2**). A direct comparison of 57 variants measured under the 10- and 20-μL conditions demonstrated a very strong correlation (Pearson r = 0.988), supporting the use of 10 μL as the standardized condition (**Figure S3**). Under this condition, all 57 variants were analyzed in three independent experiments performed on separate days, with four technical replicate wells per experiment. The mean technical-replicate SDs were 0.046, 0.063, and 0.045 for Experiments 1, 2, and 3, respectively. Among variants with mean relative activity ≥0.20, the median technical CVs were 5.8%, 7.7%, and 7.5%, respectively. Pairwise correlations of experiment-level variant activities were high across the three independent experiments (Pearson r = 0.852–0.934; **Figure S4**). The ICCs were 0.904 for consistency and 0.886 for absolute agreement. Together, these findings supported the reproducibility of variant activity measurements across independent experiments. The mean of the three experiment-level activities was therefore used as the representative activity for each variant in subsequent variant-level analyses (**Table S6**).

Among the 57 variants analyzed by QPLA, 25 were classified as reference disease-associated variants (Group A), 21 as variants with uncertain disease association (Group B), and 11 as population-associated reference variants (Group C) based on genetic and population evidence independent of QPLA activity (**Table S1**). Group A variants generally showed reduced transcriptional activity relative to wild type, whereas Group C variants predominantly retained wild-type–level activity (**Figure 2**). In contrast, Group B variants showed heterogeneous transcriptional activity, ranging from markedly reduced to near-wild-type levels.

**Figure 2.**
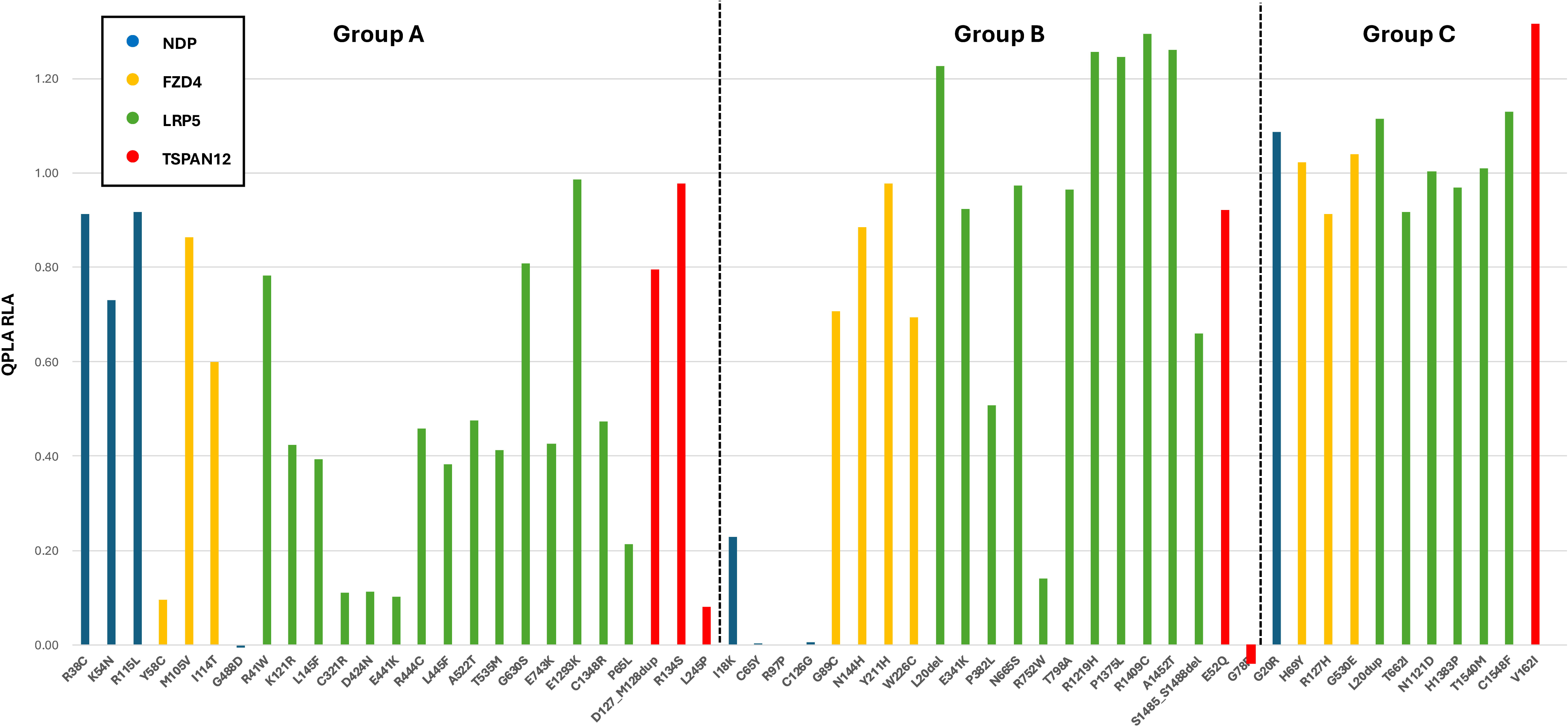
Distribution of QPLA transcriptional activity according to variant classification. Relative transcriptional activities are shown for 57 variants classified based on genetic and population evidence independent of QPLA activity: Group A, reference disease-associated variants (n = 25); Group B, variants with uncertain disease association (n = 21); and Group C, population-associated reference variants (n = 11). Relative activity was normalized to wild-type activity. Each point represents one variant. Within each group, variants are arranged from left to right in the same order as listed in **Table S1**.

ROC analysis was performed using 25 Group A and 11 Group C variants (total n = 36), excluding Group B variants because of their uncertain disease association. Using the representative activity defined as the mean of three independent experiments, QPLA discriminated Group A from Group C variants with an AUC of 0.969 (95% CI, 0.924–1.000). At an optimal relative-activity cutoff of 0.840 determined by the Youden index, 21 of 25 Group A variants and all 11 Group C variants were correctly classified, yielding a sensitivity of 84.0% (21/25) and specificity of 100% (11/11) (**Figure 3**, **Table S7**).

**Figure 3.**
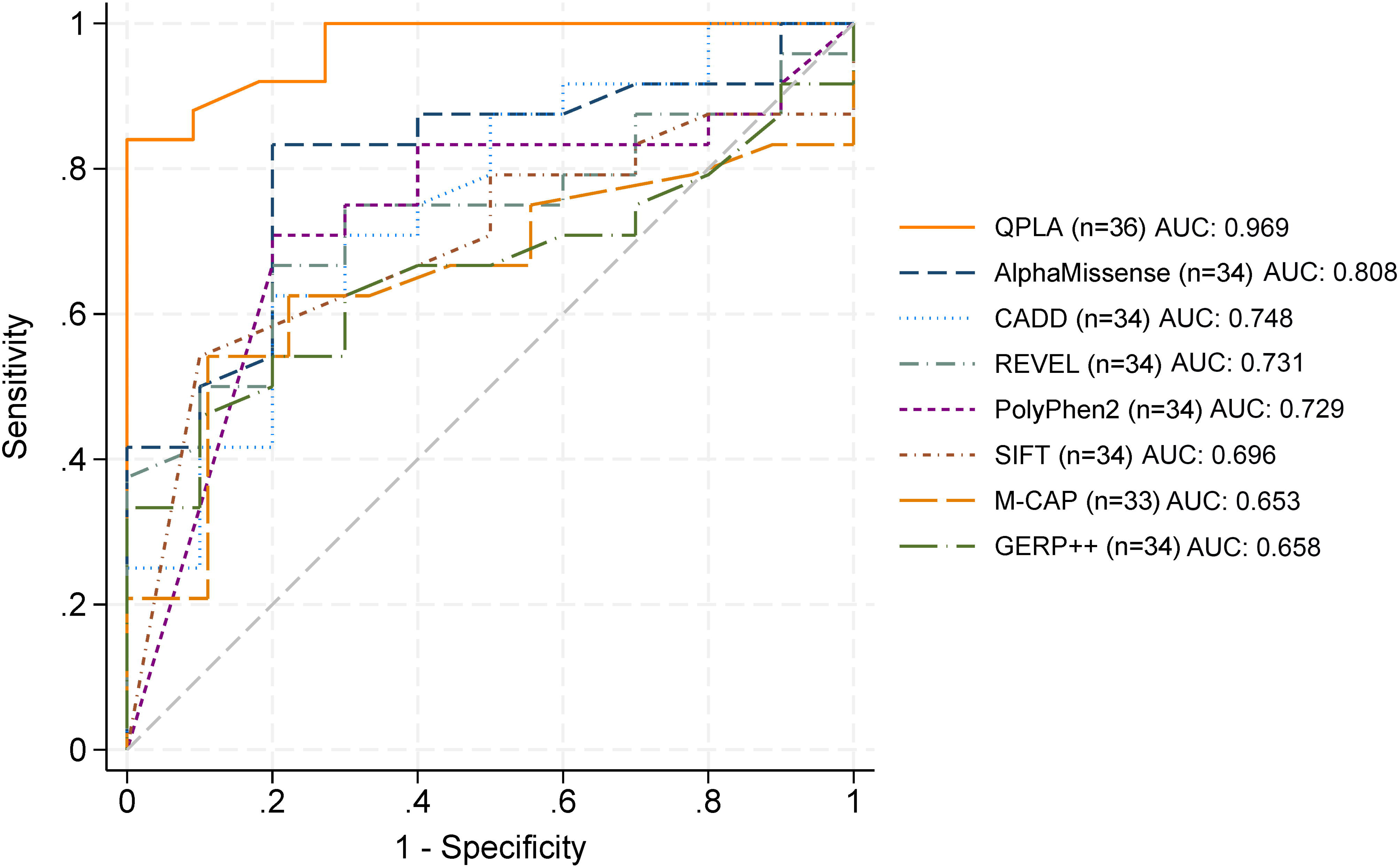
Receiver operating characteristic curves for QPLA and seven *in silico* prediction tools. ROC analyses were performed using Group A variants as the positive class and Group C variants as the negative class; Group B variants were excluded. Scores were oriented so that higher transformed values corresponded to the direction expected for Group A variants. Accordingly, QPLA relative activity and SIFT scores were inversely oriented, whereas AlphaMissense, CADD, REVEL, PolyPhen-2, M-CAP, and GERP++ scores were used in their original direction. QPLA included 36 variants (25 Group A and 11 Group C); the numbers available for individual *in silico* predictors ranged from 33 to 34 because of missing prediction scores. AUCs and the number of variants included in each analysis are shown in the figure.

The discriminatory performance of QPLA was also compared with that of seven in silico prediction tools using the same variant classification. The AUCs were 0.808 for AlphaMissense (n = 34), 0.748 for CADD (n = 34), 0.731 for REVEL (n = 34), 0.729 for PolyPhen-2 (n = 34), 0.696 for SIFT (n = 34), 0.653 for M-CAP (n = 33), and 0.658 for GERP++ (n = 34; **Figure 3**, **Table S7**). QPLA showed a higher AUC than all seven *in silico* prediction tools. In paired DeLong analyses restricted to variants for which both QPLA activity and the respective prediction score were available, the AUC difference was significant for CADD (P = 0.0122), REVEL (P = 0.0056), PolyPhen-2 (P = 0.01), SIFT (P = 0.0021), M-CAP (P = 0.0026), and GERP++ (P = 0.0017), whereas the difference from AlphaMissense did not reach statistical significance (P = 0.0607). These P values were unadjusted for multiple comparisons.

### Parallel functional comparison of QPLA and the independent-plasmid system

Across the 12 representative variants, QPLA and the four-independent-plasmid system showed a strong linear correlation in normalized variant activity (Pearson r = 0.936, P = 7.64 × 10⁻) and high concordance (Lin’s CCC = 0.912). The functional rank order of the three tested variants was preserved within each of the four genes, although quantitative differences in normalized activity were observed for individual variants. Bland-Altman analysis showed a small mean paired difference (QPLA − independent-plasmid system, 0.028) without significant proportional bias (**Figure 4, Figure S5, Table S4**).

**Figure 4.**
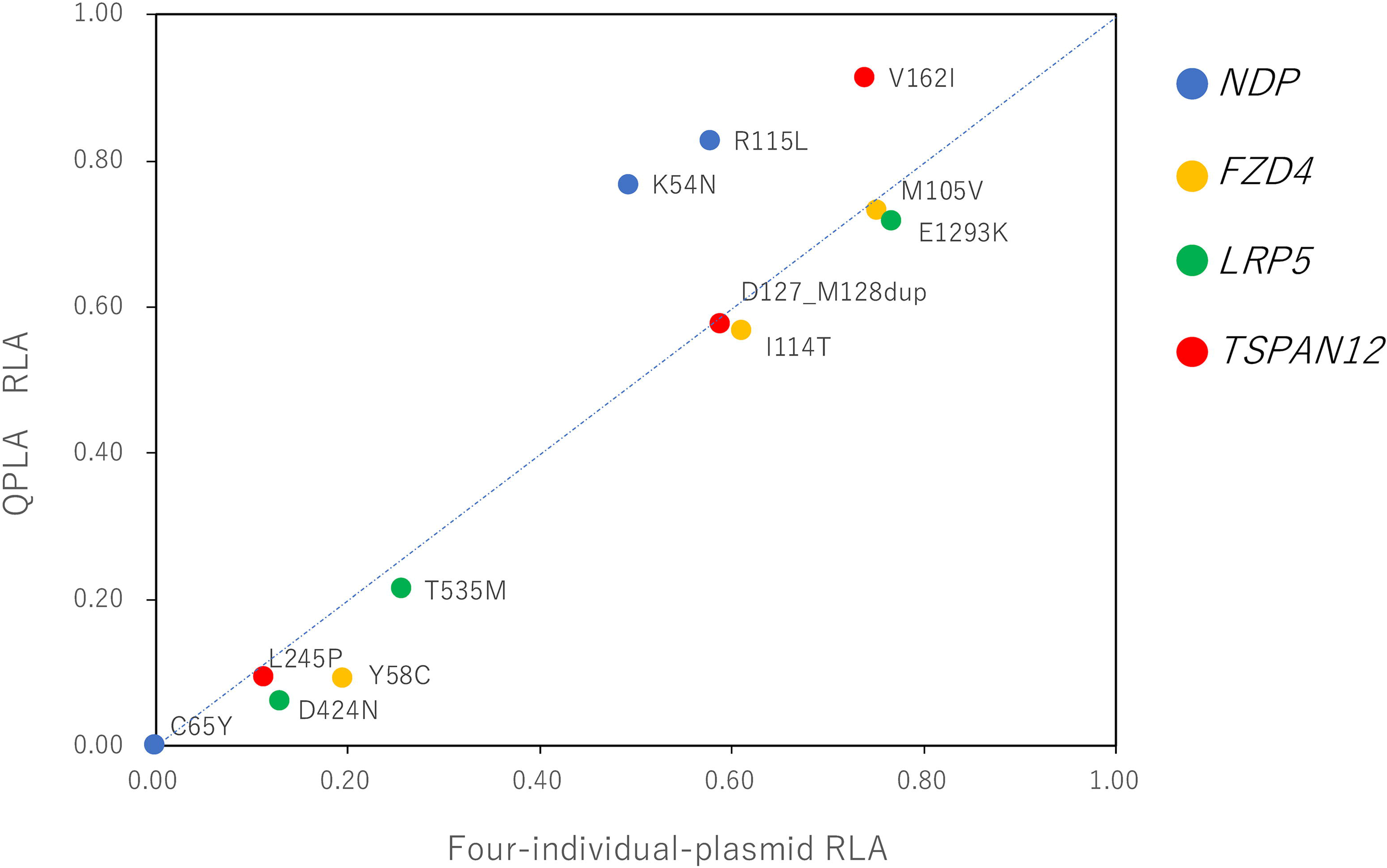
Comparison of variant-specific transcriptional activities between QPLA and the four-independent-plasmid co-transfection system. Relative transcriptional activities of 12 representative variants, comprising three variants each from *NDP*, *TSPAN12*, *FZD4*, and *LRP5*, were compared between QPLA and the four-independent-plasmid co-transfection system. Relative activity for each variant was normalized to that of the corresponding wild-type construct within each assay system. Each point represents one variant. The dashed line represents the line of identity (y = x). Pearson correlation coefficient (r) and Lin’s concordance correlation coefficient (CCC) are 0.936 and 0.912, respectively.

### Effect of TSPAN12 on variant-specific transcriptional activity

The effect of *TSPAN12* was evaluated in 22 variants (*NDP*, n = 8; *FZD4*, n = 11; *LRP5*, n = 3) using the common plate-specific four-set reference normalization described above. Across all variants, mean relative activity decreased from 0.597 in the *TSPAN12* (+) condition to 0.138 in the *TSPAN12* (-) condition (mean paired change, -0.459; paired t test, P = 2.33 × 10⁻□; Wilcoxon signed-rank test, P = 4.77 × 10⁻□). Despite this overall reduction, variant-level activities remained correlated between the two conditions (Pearson r = 0.757, P = 4.49 × 10⁻□), and the magnitude of the reduction varied among variants. Notably, *FZD4* p.M105V decreased from 1.159 with *TSPAN12* to 0.020 without *TSPAN12*, whereas variants with near-baseline activity in the *TSPAN12* (+) condition generally remained near baseline after removal of *TSPAN12* (**Figure 5, Table S5**).

**Figure 5.**
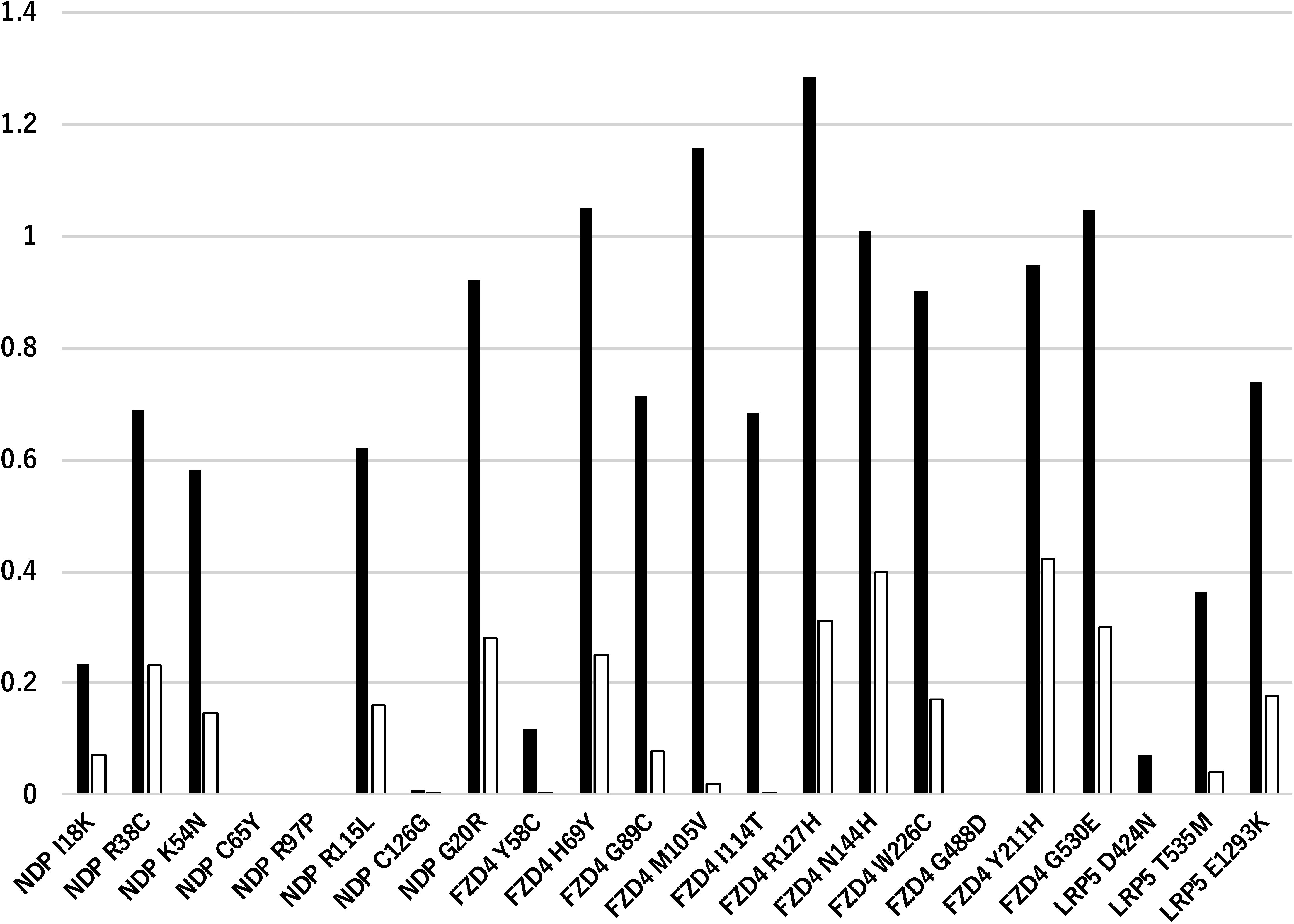
Comparison of variant-specific transcriptional activities in the presence and absence of TSPAN12. Relative transcriptional activities of 22 variants (*NDP*, n = 8; *FZD4*, n = 11; *LRP5*, n = 3) were compared between the *TSPAN12* (+) and *TSPAN12* (-) conditions using the common plate-specific four-set reference normalization. Filled squares indicate *TSPAN12* (+), and open squares indicate *TSPAN12* (-). Each pair of squares represents one variant.

## DISCUSSION

In the present study, we evaluated the transcriptional activities of 57 variants in Norrin/β-catenin signaling-related genes identified in patients with FEVR and related retinal disorders using QPLA. The variants were classified independently of QPLA results based on genetic and population evidence into reference disease-associated variants (Group A), variants with uncertain disease association (Group B), and population-associated reference variants (Group C). Group A variants generally showed reduced transcriptional activity, whereas Group C variants predominantly retained wild-type-level activity; Group B variants showed heterogeneous activity ranging from markedly reduced to near-wild-type levels. ROC analysis restricted to Groups A and C showed high discriminatory performance of QPLA, with a higher AUC than all seven *in silico* prediction tools, although the difference was not statistically significant for AlphaMissense. These findings support QPLA as a source of complementary functional evidence for variant interpretation rather than as a replacement for computational, genetic, population, or segregation data. However, because the reference set was relatively small, particularly for Group C, these findings require validation in an independent variant set.

Reporter validation using FOP-like and minimal-promoter controls further confirmed that QPLA-induced Nluc activation depended on an intact TCF/LEF response element, supporting sequence-specific measurement of TCF/LEF-dependent transcription (**Figure S1**).

Parallel comparison of QPLA with the four-independent-plasmid system showed strong overall concordance across the 12 representative variants, although quantitative differences were observed for individual variants. These findings indicate that QPLA broadly preserves variant-specific functional patterns while demonstrating that assay configuration can influence the measured magnitude of activity. Because the parallel experiments used the same stable TCF-LEF-Nluc reporter cells, they do not constitute a direct comparison with the traditional Super TOP-FLASH reporter assay. Accordingly, the present data do not establish superiority of either assay architecture.

A principal design feature of QPLA is that *NDP*, *TSPAN12*, *FZD4*, and *LRP5* are physically linked within a single plasmid as four CMV-Gene-PolyA units, thereby fixing the DNA-level stoichiometry of the four signaling components and ensuring their co-delivery. In contrast, although an equimolar mixture of four independent plasmids controls the input molar ratio, it remains susceptible to variation associated with the preparation and co-transfection of separate DNA molecules. Thus, the main methodological advantage of QPLA is control of DNA-level stoichiometry and reduction of practical variation associated with multi-plasmid preparation, rather than greater absolute transfection efficiency. Physical linkage, however, does not ensure equal mRNA or protein expression of the four components because transcription, translation, protein stability, and cellular localization remain gene dependent. The quantitative differences observed between QPLA and the independent-plasmid system are therefore best interpreted as architecture-dependent effects rather than error in either system.

The final QPLA protocol was standardized to a fixed 10-μL transfection mixture volume because reporter output varied systematically with transfection volume during optimization. Nevertheless, variant activities were highly correlated between the 10- and 20-μL conditions, and three independent experiments performed on separate days showed high inter-experiment reproducibility based on pairwise correlations and ICCs. These findings support the use of a standardized transfection condition and the reproducibility of variant activity measurements across independent experiments. The mean activity from the three independent experiments was therefore used as the representative functional value for subsequent analyses.

The QPLA system uses cells stably expressing TCF-LEF-Nluc via lentiviral integration, which minimizes variability derived from transient reporter transfection. Because reporter integration occurs randomly within the genome, insertion site and copy number may influence reporter responsiveness in single-cell clones. Therefore, we intentionally avoided single-cell cloning and instead analyzed a non-clonal polyclonal cell population, thereby averaging insertion site–dependent effects across cells and reducing bias from specific integration sites. However, the obtained values should be interpreted as representing the average promoter response of the cell population rather than that of individual cells. The quadruple-linked plasmid was relatively large (∼15.7 kb), making direct mutagenesis inefficient. Therefore, variants were first introduced into individual CMV-Gene-PolyA units, sequence-verified by full-length sequencing, and subsequently reassembled into the quadruple-linked construct.

Among the missense variants evaluated in the present study, nine had also been evaluated in previous functional studies (**Table 1**).^22^ Comparison with published data showed variant-specific differences in transcriptional activity. Seven variants showed attenuated reductions in activity in the present QPLA analysis (*FZD4*: p.Y58C, p.M105V, p.H69Y; *LRP5*: p.T1540M, p.C1548F; *NDP*: p.K54N, p.R115L), whereas two variants showed greater reductions (*LRP5*: p.R444C, p.A522T). These comparisons should be considered exploratory because experimental conditions differed among studies and some published values were estimated from figures. Luciferase assays of Norrin/β-catenin signaling are influenced by factors including expression constructs, plasmid amounts, relative amounts of signaling components, and sequence context.^6,7,10,11^ Consistent with this assay dependence, our *TSPAN12* presence/absence analysis showed that removal of *TSPAN12* altered variant activity to varying degrees. Thus, differences between QPLA and previously reported assays should not be interpreted as evidence that either system more accurately reflects the biological effect of an individual variant.

**Table 1.**
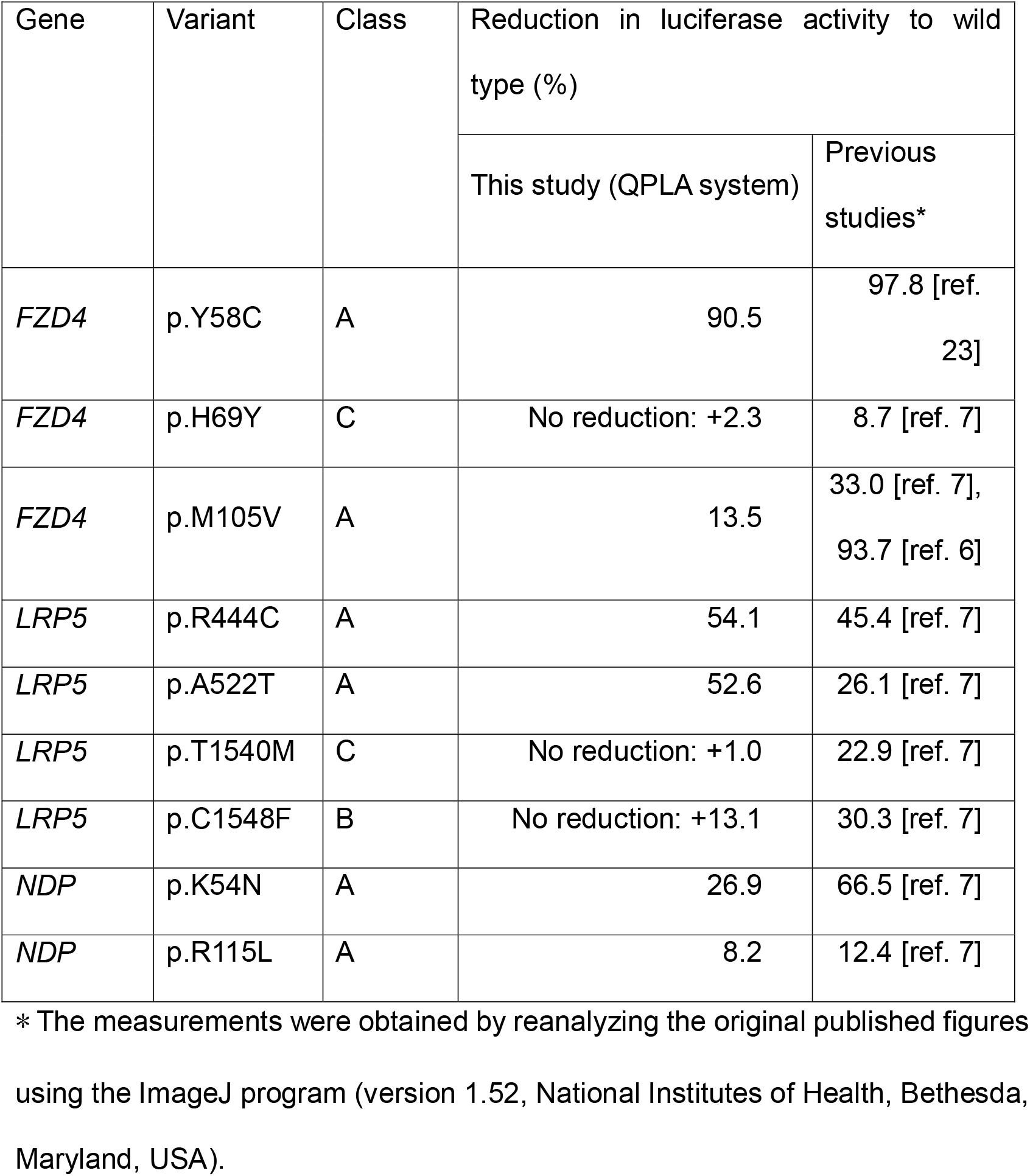
Compared reduction in luciferase activity of QPLA system from those of previous studies.

| Gene | Variant | Class | Reduction in luciferase activity to wild type (%) |  |
|  |  |  | This study (QPLA system) | Previous studies* |
|---|---|---|---|---|
| *FZD4* | p.Y58C | A | 90.5 | 97.8 [ref. 23] |
| *FZD4* | p.H69Y | C | No reduction: +2.3 | 8.7 [ref. 7] |
| *FZD4* | p.M105V | A | 13.5 | 33.0 [ref. 7], 93.7 [ref. 6] |
| *LRP5* | p.R444C | A | 54.1 | 45.4 [ref. 7] |
| *LRP5* | p.A522T | A | 52.6 | 26.1 [ref. 7] |
| *LRP5* | p.T1540M | C | No reduction: +1.0 | 22.9 [ref. 7] |
| *LRP5* | p.C1548F | B | No reduction: +13.1 | 30.3 [ref. 7] |
| *NDP* | p.K54N | A | 26.9 | 66.5 [ref. 7] |
| *NDP* | p.R115L | A | 8.2 | 12.4 [ref. 7] |

\* The measurements were obtained by reanalyzing the original published figures using the ImageJ program (version 1.52, National Institutes of Health, Bethesda, Maryland, USA).

*FZD4* p.M105V provides a useful example of the influence of assay context. Its relative activity decreased from 1.159 in the *TSPAN12* (+) condition to 0.020 after removal of *TSPAN12*. However, substantial decreases were also observed for variants in *FZD4*, *NDP*, and *LRP5*, indicating that the p.M105V finding does not represent a unique *TSPAN12*-mediated rescue effect. Rather, *TSPAN12* increased reporter output across variants under the present assay conditions, although the magnitude of this effect varied among variants.^8,9,23^ Because removal of *TSPAN12* broadly reduced reporter activity, discrepancies between QPLA and previously published assays cannot be attributed to *TSPAN12* alone; other differences in assay configuration may also contribute. QPLA should therefore be viewed as a functional assay within a defined four-component Norrin/FZD4/LRP5/TSPAN12 signaling context rather than as a system that is intrinsically more physiologic or more accurate than other assay configurations. Its results should be integrated with genetic, population, segregation, and complementary functional evidence.

Among the in-frame variants evaluated in the present study, *LRP5* p.S1485_S1488del and *TSPAN12* p.D127_M128dup showed reductions in transcriptional activity of 34% and 20%, respectively. Both variants are insertion-deletion variants located within conserved intracellular C-terminal regions. In contrast, *LRP5* p.L20del and p.L20dup showed relative activities of +23% and +12% compared with wild type, respectively, without clear reduction in QPLA activity, although these variants have previously been reported to affect transcriptional activity.^24^ These findings further illustrate that functional effects measured by QPLA may differ from those observed in other assay systems. Therefore, preserved QPLA activity should not be interpreted as evidence against a functional effect or disease association, particularly when other genetic or functional evidence is available.

This study has several limitations. First, although QPLA showed good reproducibility across three independent experiments, long-term stability across extended cell passages was not established. In addition, the reporter cells were derived from a GFP-positive polyclonal population rather than a single clone and may therefore retain cellular heterogeneity. Expression of the individual signaling components at the RNA and protein levels was not directly assessed, and complementary functional analyses, including protein-binding and rescue assays, were not performed. Thus, QPLA measures transcriptional reporter activity but does not directly define the molecular mechanisms underlying altered signaling. Second, direct comparison with the four-independent-plasmid system was limited to 12 representative variants and does not establish numerical equivalence or superiority of either architecture or constitute a direct comparison with conventional Super TOP-FLASH assays. Third, the *TSPAN12* presence/absence analysis was limited to 22 selected variants with unequal representation across genes, and the molecular mechanisms underlying differences in reporter activity were not directly examined. Fourth, comparisons with previous functional studies were limited to a subset of variants and should be considered exploratory because of differences in assay conditions. Fifth, the present study was not designed to establish the pathogenicity of individual variants. Although Group A variants were selected based on low population frequency and independent genetic evidence supporting disease association, but not all were individually classified as pathogenic or likely pathogenic according to ACMG/AMP criteria. Similarly, Group C comprised population-associated reference variants rather than variants definitively established as benign. Thus, the ROC analysis should be interpreted as discrimination between reference disease-associated and population-associated variants rather than between definitively pathogenic and benign variants. Preserved QPLA activity does not exclude a biologically relevant functional defect. Moreover, the relatively small ROC reference set was used both to determine the optimal cutoff and to estimate diagnostic performance, potentially resulting in optimistic estimates that require validation in an independent dataset. Finally, among Norrin/β-catenin signaling-related genes, *CTNNB1*, an intracellular signaling factor, was not included in the present study. *CTNNB1*-associated disease has a clinical spectrum distinct from the four genes analyzed here. ^25,26^ Exogenous *CTNNB1* reporter assays in HEK293T cells are also affected by endogenous β-catenin, complicating assessment of pure loss-of-function effects. ^27,28^

In conclusion, the QPLA system provides a platform for systematic functional evaluation of Norrin/β-catenin signaling variants in FEVR-associated genes. QPLA may provide useful complementary functional evidence for variant interpretation, although assay-dependent effects indicate that its results should be interpreted together with genetic, population, segregation, and other available evidence.

## Data Availability

All data produced in the present work are contained in the manuscript

## ACKNOWLEDGEMENTS

The work was supported by the Japan Society for the Promotion of Science Grant-in-Aid for Scientific Research (23K09053 to HK); Health and Labour Sciences Research Grants of Research on intractable disease, (JPMH23FC1043, JPMH26FC1044 to HK) from the Ministry of Health, Labour and Welfare, Japan. The authors used ChatGPT (OpenAI, GPT-5.3) for English-language editing of the manuscript. Subsequently, the authors made all necessary revisions and take full responsibility for the content.

## Notes

### Competing Interest Statement

The authors have declared no competing interest.

