## Supplementary Methods for "Development of a quadruple-plasmid luciferase assay system for functional evaluation of FEVR-associated Norrin/β-catenin signaling variants"

**Optimization of the fixed transfection mixture volume**

To determine an appropriate transfection mixture volume for the standardized QPLA assay, fixed volumes of 50, 40, 30, 20, 10, and 5 μL were compared. The transfection mixture was prepared as described in the main Methods using 1 μg total DNA, 20 μL Opti-MEM, 2 μL X-tremeGENE 9 DNA Transfection Reagent, and culture medium to a final mixture volume of 200 μL. Each specified volume was added directly to reporter cells cultured in 50 μL of medium. Each volume represented an independent fixed-volume transfection condition; no serial transfer between wells was performed.

Forty-eight hours after transfection, NanoLuc and firefly luciferase activities were measured, and reporter activity was calculated as the Nluc/Fluc ratio. Mean reporter activity and variability were compared across the six transfection volumes. Based on these optimization experiments, 10 μL was selected as the standardized transfection mixture volume for subsequent variant analyses (**Figure S2**).

**Comparison of the 10- and 20-μL transfection conditions**

To evaluate whether the standardized 10-μL condition preserved variant-specific functional measurements obtained at a larger transfection volume, the 57 variants were analyzed in parallel using fixed transfection mixture volumes of 10 and 20 μL under otherwise identical assay conditions.

For each construct, reporter activity was calculated as the Nluc/Fluc ratio and normalized using the corresponding wild-type and gene-specific baseline controls according to the normalization procedure described in the main Methods. Concordance between the 10- and 20-μL conditions was assessed across variant-level mean activities using Pearson correlation, Spearman rank correlation, Lin’s concordance correlation coefficient (CCC), and linear regression. Technical variability was additionally evaluated using the coefficient of variation (CV) (**Figure S3**).

**Assessment of QPLA reproducibility across independent experiments**

Reproducibility of the standardized QPLA assay was assessed using all 57 variants. Each variant was analyzed in three independent transfection experiments performed on separate days. Within each experiment, four technical replicate wells were measured for each construct.

Reporter activity was calculated as the background-corrected Nluc/Fluc ratio. Normalization was performed independently for each plate. The common four-gene wild-type construct (4-set WT) on the corresponding plate was assigned a relative activity of 1, whereas the gene-specific deletion construct corresponding to the gene being evaluated was assigned an activity of 0. Relative activity was calculated as:

$$\text{Relative activity}=\frac{R_{\text{sample}}-R_{\text{baseline}}}{R_{\text{WT}}-R_{\text{baseline}}},$$

where $R$represents the Nluc/Fluc ratio.

The four technical replicate wells were first averaged to obtain one experiment-level value for each variant. The three experiment-level values were then averaged to obtain the final representative activity used for subsequent variant classification and ROC analyses. Technical replicate wells were therefore not treated as independent biological observations.

Within-experiment precision was evaluated using the SD and CV of the four technical replicate wells. Because CV becomes unstable when the mean activity approaches zero, CV values were interpreted primarily for constructs with mean relative activity ≥0.20. Between-experiment reproducibility was assessed using pairwise Pearson and Spearman correlations among the three independent experiments and intraclass correlation coefficients calculated using two-way single-measure models for both consistency and absolute agreement. Experiment-specific and final three-experiment activities are provided in **Table S6**, and pairwise reproducibility plots are shown in **Figure S4**.

**Agreement analysis between QPLA and the four-independent-plasmid system**

To assess the effect of expression architecture on variant-specific functional measurements, 12 representative variants were analyzed using both QPLA and a four-independent-plasmid cotransfection system. Three variants were selected from each of NDP, TSPAN12, FZD4, and LRP5 to represent a range of functional activities.

For the independent-plasmid system, individual expression plasmids encoding NDP, TSPAN12, FZD4, and LRP5 were mixed at matched molar ratios. Total DNA mass and DNA solution volume were matched between experimental conditions, with an empty vector added where necessary for DNA-mass adjustment. Transfections were performed using the standardized 10-μL condition, with four technical replicate wells per construct. These experiments were performed independently of the three-day reproducibility analysis of the 57 variants.

Reporter activity was calculated as Nluc/Fluc. Because QPLA and the four-independent-plasmid system represent different expression architectures, normalization was performed separately within each system. The corresponding wild-type construct was assigned an activity of 1 and the gene-specific deletion control an activity of 0.

Agreement across the 12 variant-level mean activities was assessed using Pearson correlation, Spearman rank correlation, Lin’s CCC, and linear regression. Wild-type and deletion controls were excluded from correlation and agreement analyses because their activities were fixed by definition at 1 and 0, respectively. Systematic differences between the two assay architectures were further evaluated using Bland–Altman analysis, with the difference defined as QPLA minus four-independent-plasmid activity. Paired t tests and Wilcoxon signed-rank tests were additionally performed as secondary analyses of the variant-level paired measurements. Gene-specific rank order was examined descriptively because only three variants were evaluated per gene (**Figure S5** and **Table S4**).

**Evaluation of the effect of TSPAN12 on variant-specific transcriptional activity**

To determine how the presence of TSPAN12 affected measured Norrin/β-catenin signaling, 22 variants were evaluated using linked constructs containing or lacking TSPAN12. The analysis included eight NDP variants, 11 FZD4 variants, and three LRP5 variants. Four-gene linked constructs containing NDP, TSPAN12, FZD4, and LRP5 represented the TSPAN12-positive condition, whereas corresponding three-gene linked constructs lacking TSPAN12 represented the TSPAN12-negative condition. Each condition was measured in four technical replicate wells using the standardized 10-μL transfection protocol.

To permit direct evaluation of the reduction in signaling caused by TSPAN12 removal, the TSPAN12-positive and TSPAN12-negative constructs were normalized using a common plate-specific reference rather than being independently rescaled. For each plate, the four-gene wild-type construct was assigned an activity of 1. The corresponding gene-specific deletion construct in the four-gene system was assigned an activity of 0. The same wild-type and baseline reference values were then applied to both the TSPAN12-positive and TSPAN12-negative samples:

$$\text{Relative activity}=\frac{R_{\text{sample}}-R_{\text{4-set baseline}}}{R_{\text{4-set WT}}-R_{\text{4-set baseline}}}.$$

This normalization preserves the absolute reduction in reporter activity associated with removal of TSPAN12 and avoids forcing the TSPAN12-negative wild-type construct to an activity of 1.

For each variant, the mean and SD of the four technical replicate wells were calculated. The effect of TSPAN12 removal was expressed as the paired difference:

$$\Delta=\text{TSPAN12(-) activity}-\text{TSPAN12(+) activity}.$$

Variant-level TSPAN12-positive and TSPAN12-negative mean activities were compared using paired t tests and Wilcoxon signed-rank tests. Preservation of variant-specific functional ordering between the two conditions was evaluated using Pearson and Spearman correlations. Gene-specific results were interpreted descriptively because the number of variants differed among genes. Gene-specific mean ± SD plots are shown in **Figure 5**, and individual variant results are provided in **Table S5**.

**Supplementary statistical analysis of ROC performance**

For the final ROC analysis, the representative QPLA activity of each variant was defined as the mean of the three independent experiment-level values described above. Group A variants were used as the disease-associated positive reference group, whereas Group C variants were used as the population-associated negative reference group. Group B variants were excluded because their disease association was uncertain.

ROC curves and AUCs with 95% confidence intervals were calculated for QPLA and seven in silico prediction tools: AlphaMissense, CADD, REVEL, PolyPhen-2, SIFT, M-CAP, and GERP++. Scores were oriented so that higher transformed values corresponded to stronger evidence for Group A. Accordingly, QPLA activity and SIFT scores were inversely oriented, whereas the remaining prediction scores were analyzed in their original direction.

The optimal QPLA activity cutoff was determined using the Youden index. Sensitivity and specificity were calculated at this cutoff. For paired comparisons between QPLA and each in silico prediction tool, analyses were restricted to variants for which both QPLA activity and the respective prediction score were available. AUCs were compared using paired DeLong tests. Consequently, the QPLA AUC in individual paired comparisons could differ slightly from the overall QPLA AUC because the available sample size varied among prediction tools. All DeLong P values were two-sided and were reported without adjustment for multiple comparisons (**Table S7**).
