## Supplementary Figures for "Development of a quadruple-plasmid luciferase assay system for functional evaluation of FEVR-associated Norrin/β-catenin signaling variants"

**Figure S1**

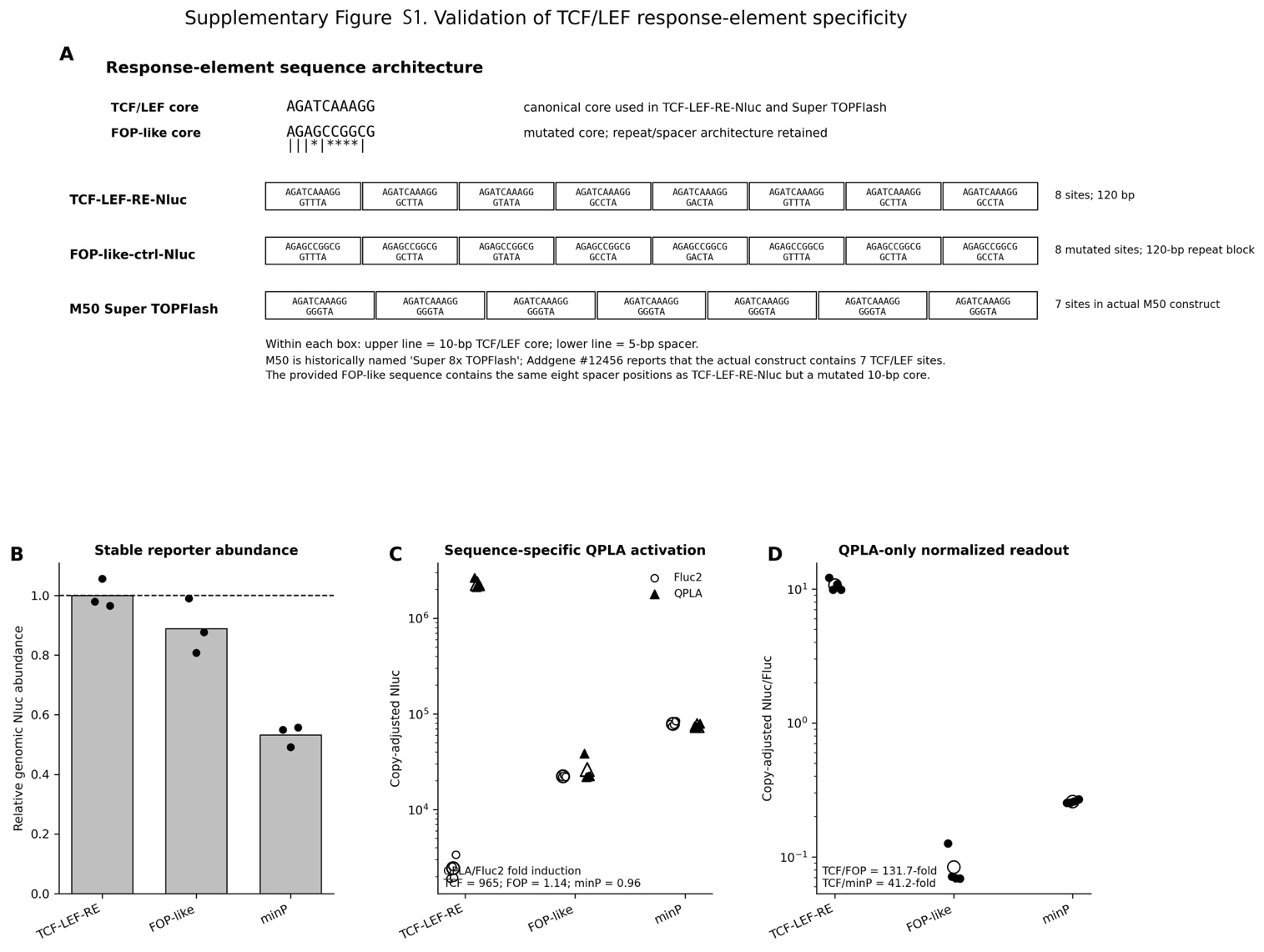

**Figure S1.** Validation of TCF/LEF response-element specificity. (A) Comparison of response-element architectures. TCF-LEF-RE-Nluc contains eight copies of the canonical 10-bp TCF/LEF core sequence AGATCAAAGG separated by 5-bp spacers. The FOP-like control retains the same eight-repeat spacer architecture but contains the mutated core AGAGCCGGCG. For reference, the M50 Super 8x TOPFlash construct is shown with the same canonical TCF/LEF core; the Addgene record for M50 (plasmid #12456) notes that the actual construct contains seven TCF/LEF sites despite its historical “8x” name. (B) Relative genomic abundance of the stably integrated Nluc reporter estimated by genomic qPCR using ACTB as the reference and normalized to TCF-LEF-RE-Nluc = 1. (C) Copy-adjusted Nluc in stable TCF-LEF-RE-Nluc, FOP-like-ctrl-Nluc, and minP-Nluc reporter cells after transfection with QPLA or the Fluc2 negative-control plasmid. QPLA increased the TCF-LEF-RE reporter approximately 965-fold relative to Fluc2, whereas FOP-like and minP reporters were essentially unchanged. (D) Secondary analysis restricted to QPLA-treated cells using copy-adjusted Nluc/Fluc. TCF-LEF-RE activity was 131.7-fold higher than FOP-like and 41.2-fold higher than minP. Reporter-assay data are from the 10-μL transfection-mixture condition.

**Figure S2. Transfection volume optimization**

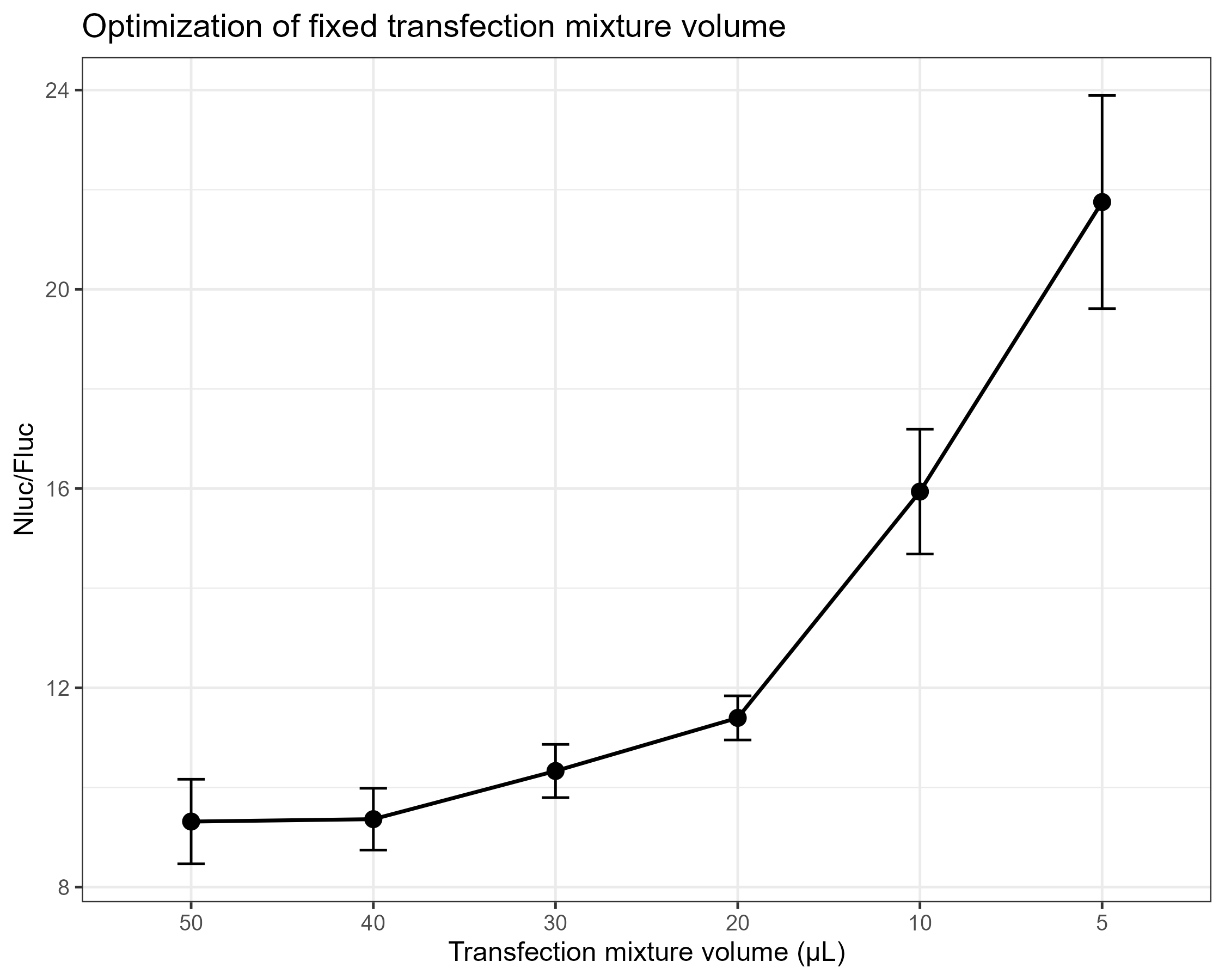

**Figure S3. Overall correlation of relative activity between 20 uL and 10 uL**

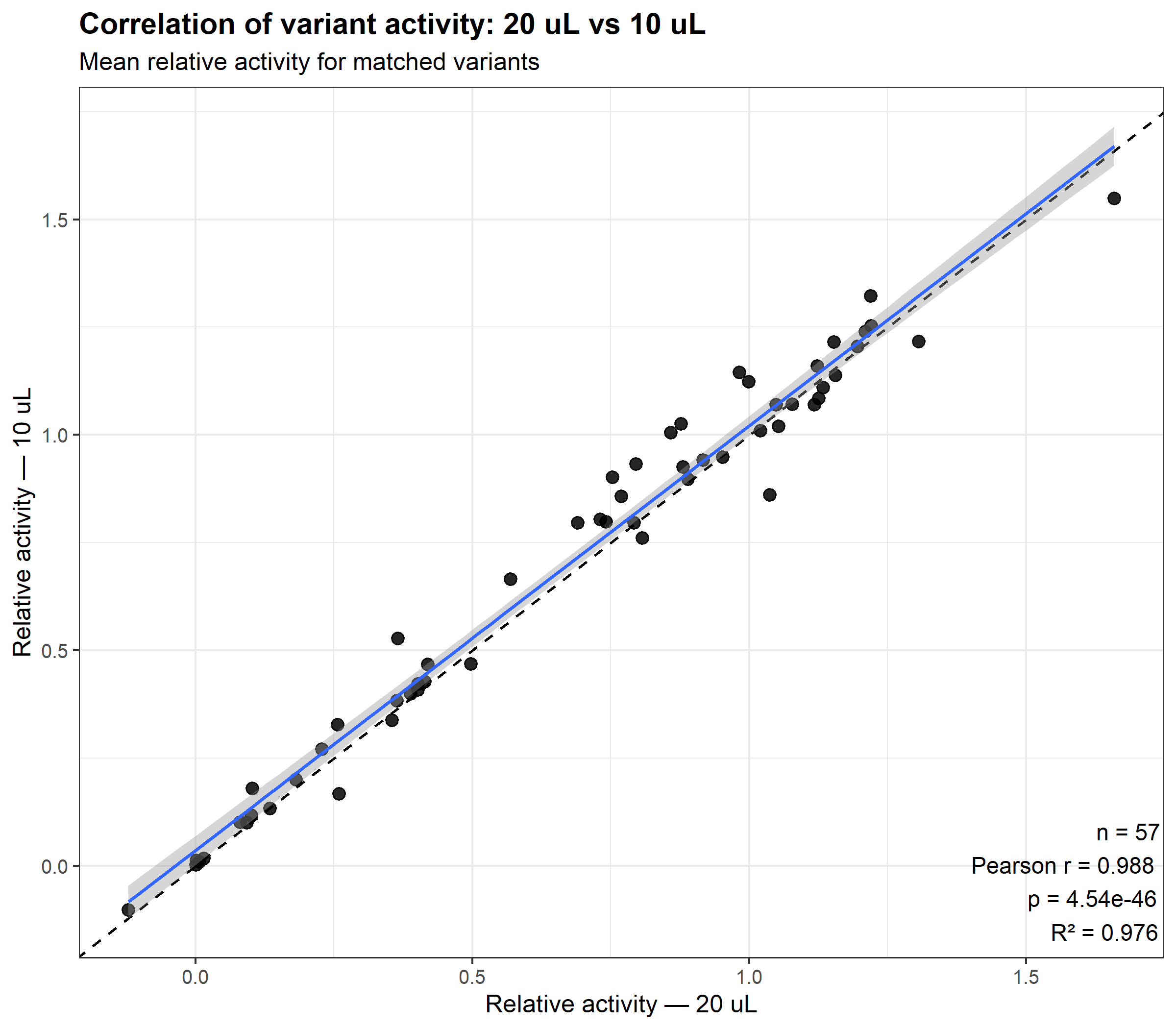

**Figure S4. Reproducibility of QPLA relative activity measurements across three independent experiments**

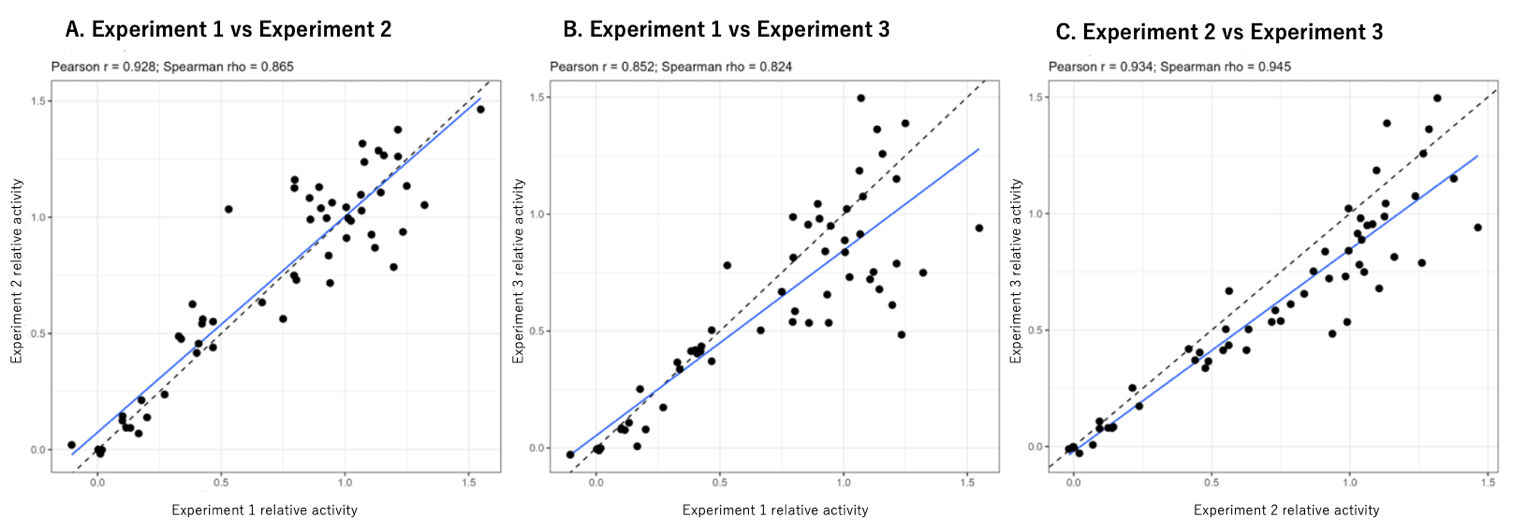

Pairwise comparisons of relative transcriptional activity for the 57 variants are shown between independent experiments: (A) Experiment 1 versus Experiment 2, (B) Experiment 1 versus Experiment 3, and (C) Experiment 2 versus Experiment 3. Each point represents one variant. Pearson correlation coefficients (r) and Spearman rank correlation coefficients (ρ) are shown for each comparison. The solid line represents the linear regression line, and the dashed line represents the line of identity (y = x).

**Figure S5. Bland-Altman comparison between QPLA and the four-independent-plasmid co-transfection system**

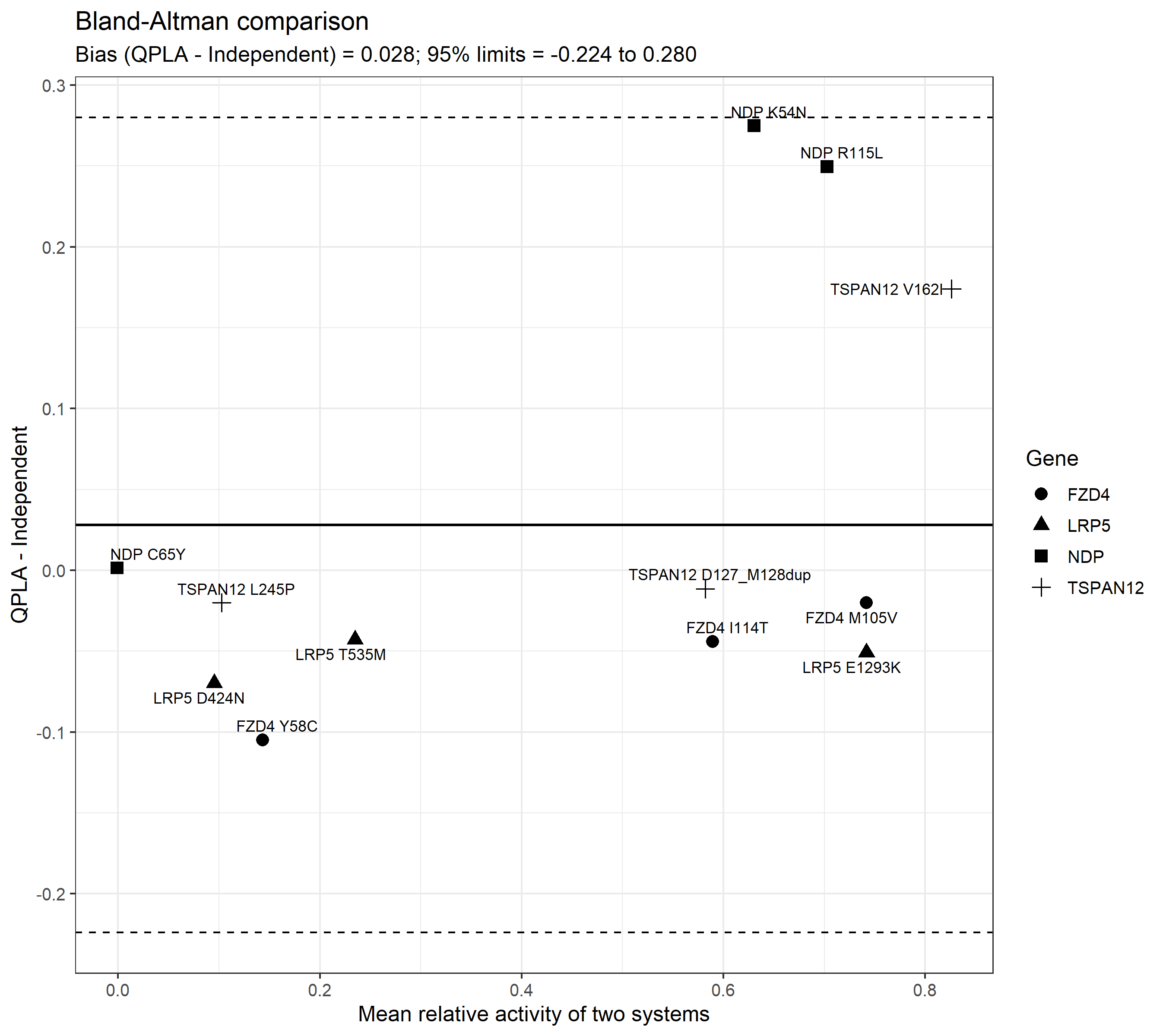
