## Supplementary Tables S2 S3 S4 S5 S7 for "Development of a quadruple-plasmid luciferase assay system for functional evaluation of FEVR-associated Norrin/β-catenin signaling variants"

**Table S2. Primer pairs used for site-directed mutagenesis of NDP, TSPAN12, FZD4, and LRP5**

| Oligo sequence (5' to 3') | Oligo sequence (5' to 3').1 | Oligo name |
| --- | --- | --- |
| TGTTGGTGGACATCACTTCAGGCATGTGGA | GAAGTGATGTCCACCAACAAAGACATAAAA | FZD4 G488D |
| TGAAGCCTGAAAAAGGCAGTGAGACTGTGG | CTGCCTTTTTCAGGCTTCACCCAACCATTT | FZD4 G530E |
| ATCCAGTACTGCTGCTCCAGCCAGCTGCAG | TGGAGCAGCAGTACTGGATGAGCGGTGTGA | FZD4 G89C |
| CTGGTTGGGTACGAGCTGCAGACGGACGCC | GCAGCTCGTACCCAACCAGGTTGGGCATCT | FZD4 H69Y |
| ACATCCCCACTGGCCCATGCGGCGGCATGT | CATGGGCCAGTGGGGATGTTGATCTTCTCT | FZD4 I114T |
| TATGTGCCAGTGTGCACAGAGAAGATCAAC | CTGTGCACACTGGCACATAAACAGAACAAA | FZD4 M105V |
| GAGAGTCTGCACTGCAGCAAATTCCCACCA | TGCTGCAGTGCAGACTCTCTGGCCAGGCAA | FZD4 N144H |
| TCAAGAGACACTGTGAACCCGTCCTGAAGG | GGTTCACAGTGTCTCTTGACTGAAAGACAC | FZD4 R127H |
| GGCTGTGTGTGCCAGCCTGTGTTTCATCTC | CAGGCTGGCACACACAGCCATCCAGATATC | FZD4 W226C |
| GCTGGCTTACACAGCCGCTCAGCCAAGGAG | AGCGGCTGTGTAAGCCAGCATCATAGCCAC | FZD4 Y211H |
| ACCTCGGCTGCAACGTGACCAAGATGCCCA | GTCACGTTGCAGCCGAGGTTCTGGCACATG | FZD4 Y58C |
| ACAGGCATCACATGCGGAAAGTCCATGATG | TTCCGCATGTGATGCCTGTGAAGGGGCCAT | LRP5 A1452T |
| TGGGGAGACACCAAGACAGACAAGATCGAG | CTGTCTTGGTGTCTCCCCAGTAGAGCTTCC | LRP5 A522T |
| AGCGGCCAGCGTGTCCTCATCAAACAGCAG | TGAGGACACGCTGGCCGCTCGCACACCGGA | LRP5 C1348R |
| CCGACGTGTTTGACAGCGACTACAGCGCCA | TCGCTGTCAAACACGTCGGTGCTGCAGGGC | LRP5 C1548F |
| TTCTACACACGCGCCTGCCCCACGGGTGTG | GGCAGGCGCGTGTGTAGAAAGGCTCGCTTG | LRP5 C321R |
| ATCGCGGTCAACTGGGTGGCCCGAAACCTC | CCACCCAGTTGACCGCGATGCCATCGGGGT | LRP5 D424N |
| AGCGACGAGAAGGGCTGCCCCGTGTGCTCC | GGCAGCCCTTCTCGTCGCTCTGGTCATCGC | LRP5 E1293K |
| GCAGGAGCCAAGGAGGTGCTGCTGCTGGCC | GCACCTCCTTGGCTCCTGCCTTACACGTCC | LRP5 E341K |
| GACCGCATCAAGGTGACGCGCCTCAACGGC | GCGTCACCTTGATGCGGTCCGTGCCCGTGT | LRP5 E441K |
| AACAGAATCAAAGTGGCGCGGCTGGACGGG | GCGCCACTTTGATTCTGTTGGTCCCAGTGT | LRP5 E743K |
| TGCCCCATCAGCCTGGAGCTGCTGAGTGAC | GCTCCAGGCTGATGGGGCAGCCACACCGGG | LRP5 G630S |
| GCCCGGCCCCCAGCAGTGCCATCGGGCCCG | GCACTGCTGGGGGCCGGGCTGTCGTCTGAG | LRP5 H1383P |
| TGGGCAAGAGGCTGTACTGGACGGACTCAG | CAGTACAGCCTCTTGCCCACCCAGTCGCAG | LRP5 K121R |
| CGGAAGGTGTTCTTCTGGCAGGACCTTGAC | GCCAGAAGAACACCTTCCGGGATGTGCCAT | LRP5 L145F |
| CTGCTGCTGGCGCTGTGCGGCTGCCCGGCC | GCACAGCGCCAGCAGCAGCAGCAGCAGCAG | LRP5 L20DEL |
| GCTGTTACTCGCGCTGTGCGGCTGCCCGGC | ACAGCGCGAGTAACAGCAGCAGCAGCAGCA | LRP5 L20DUP |
| GTGACGCGCTTCAACGGCACCTCCCGCAAG | TGCCGTTGAAGCGCGTCACCTCGATGCGGT | LRP5 L445F |
| GTGGTGGACGACACACTGGGCAAGCTGTTC | CCAGTGTGTCGTCCACCACCAGGGCCACAG | LRP5 N1121D |
| CCAATAACAGCGACGTGGCCATCCCGCTCA | GCCACGTCGCTGTTATTGGTCTCGAGGGAG | LRP5 N665S |
| TCACCAAGCTGCCCTCAGACGACAGCCCGG | TCTGAGGGCAGCTTGGTGATTTCACACATG | LRP5 P1375L |
| ACTACGACCTGCTAGAGGGCTATGTCTACT | CCCTCTAGCAGGTCGTAGTCGATGGCAATG | LRP5 P382L |
| CATGTGCCCATGACAATGGTGGCTGCTCCC | CCATTGTCATGGGCACATGGGTGGGCTGAG | LRP5 R1219H |
| GTGTGCCAGTGCGTGGTGTGCCAGCGCTAT | ACACCACGCACTGGCACACAAAATAGACAC | LRP5 R1409C |
| GCCAACCGCTGGGACGTACGGCTGGTGGAC | GTACGTCCCAGCGGTTGGCAAATAGCAGGA | LRP5 R41W |
| GAGGTGACGTGCCTCAACGGCACCTCCCGC | CGTTGAGGCACGTCACCTCGATGCGGTCCG | LRP5 R444C |
| GGGCAGTTCTGGCAAGTCCTCGTGTGGAGG | GGACTTGCCAGAACTGCCCGTCCAGCCGCG | LRP5 R752W |
| CGTCCAGCACGAAGGCCACGCTGTACCCGC | TGGCCTTCGTGCTGGACGAGGCCCCTGTGA | LRP5 S1485_S1488DEL |
| CGCCCCCGATGACGCCCTGCAGCACCGACG | CAGGGCGTCATCGGGGGCGCCATTCCTCGA | LRP5 T1540M |
| TTGATGGGATGAAGAGGCGGACCCTCCTGG | CGCCTCTTCATCCCATCAACATTGATCACC | LRP5 T535M |
| CCCTCGAGATCAATAACAACGACGTGGCCA | TTGTTATTGATCTCGAGGGAGATCCTGTGG | LRP5 T662I |
| AACTGCATGGCGCTGGTGGACAAGGTGGGC | CCACCAGCGCCATGCAGTTGGTCCCGTCCA | LRP5 T798A |
| ATCCTCTCCGGTCACTGCGAGGAATGCAAT | CGCAGTGACCGGAGAGGATGTACCGGTAGG | NDP C126G |
| TGGCCAGGTACGAGGGGCACTGCAGCCAGG | TGCCCCTCGTACCTGGCCAGGAGCACCATC | NDP C65Y |
| GTGATAATGAGAGATACAGACAGTAAAACG | CTGTATCTCTCATTATCACCAGCAGGGAGA | NDP G20R |
| TGCTGGTGAAAATGGGAGATACAGACAGTA | TCTCCCATTTTCACCAGCAGGGAGAGCATA | NDP I18K |
| ATTGTACAACTGTAGCTCAAAGATGGTGCT | TGAGCTACAGTTGTACAATGGGTGACTGAT | NDP K54N |
| GGGGCATGCTACTCACTGCCACCTACCGGT | GCAGTGAGTAGCATGCCCCCTGAGCATCGC | NDP R115L |
| GACCCTCGATGCTGCATGAGGCACCACTAT | TCATGCAGCATCGAGGGTCCGAGTCCATTA | NDP R38C |
| ACTGCTGCCCGCCCCAGACTTCCAAGCTGA | GTCTGGGGCGGGCAGCAGTGACAGGAGGAA | NDP R97P |
| TATGGATATGGTCACTTTGAAAGCCAGGAT | AGTGACCATATCCATATCTGACCATTGTAC | TSPAN12 D127_M128DUP |
| ACGAGGGTACAGGAAGCAGTCATTTTGACT | CTGCTTCCTGTACCCTCGTTTCTGCAGTTA | TSPAN12 E52Q |
| ATCATTGTGAGGATGTTAGGATATTGTGGA | CTAACATCCTCACAATGATAAGGAAACAGC | TSPAN12 G78R |
| TTACTCTGCCCTGGGCTCTGTATTATGATA | AGAGCCCAGGGCAGAGTAATGGTGAGAATC | TSPAN12 L245P |
| TGGTTCATCTGGTCATGATTGCTGTTTGCT | ATCATGACCAGATGAACCACAGGAAAGTAA | TSPAN12 P65L |
| GAAAGCCAGCATGACAAATTATGGATTACC | ATTTGTCATGCTGGCTTTCAAAGTGACCAT | TSPAN12 R134S |
| TGCTGTGGAATAGTATATTTCACTGACTGG | AATATACTATTCCACAGCACTTAAACTCTC | TSPAN12 V162I |

**Table S3**. **Restriction enzyme sites used for cutting and ligation of CMVpromoter7‒Gene‒BG**

| Construct | 5′-site | 3′-site |
| --- | --- | --- |
| CMVpromoter7‒NDP‒BGHpoly(A) | BcuI (SpeI) | Bsu15I (ClaI) |
| CMVpromoter7‒TSPAN12‒BGHpoly(A) | Bsu15I (ClaI) | NheI |
| CMVpromoter7‒FZD4‒BGHpoly(A) | NheI | Bsp119I (BstBI) |
| CMVpromoter7‒LRP5 (BamHI) | Bsp119I (BstBI) | BamHI |
| LRP5 (BamHI)* | BamHI | XbaI |

*The BGH poly(A) sequence was derived from the NTFL-cassette plasmid.

**Table S4. Comparison of variant-specific relative activities between QPLA and the four-independent-plasmid co-transfection system**

| **Gene** | **Variant** | **Mean**  **Relative**  **Activity**  **Independent** | **Mean**  **Relative**  **activity**  **QPLA** | **SD**  **Relative**  **Activity**  **Independent** | **SD**  **Relative**  **Activity**  **QPLA** | **CV**  **Relative**  **Activity**  **Percent**  **Independent** | **CV**  **Relative**  **Activity**  **Percent**  **QPLA** | **Mean**  **Nluc**  **Fluc**  **Independent** | **Mean**  **Nluc**  **Fluc**  **QPLA** | **Mean**  **Fluc**  **Independent** | **Mean**  **Fluc**  **QPLA** | **Mean**  **Nluc**  **Independent** | **Mean**  **Nluc**  **QPLA** | **Difference**  **QPLA**  **Minus**  **Independent** | **Absolute**  **difference** | **Mean**  **of**  **two**  **systems** | **Expression**  **order** |
| --- | --- | --- | --- | --- | --- | --- | --- | --- | --- | --- | --- | --- | --- | --- | --- | --- | --- |
| **NDP** | K54N | 0.49 | 0.77 | 0.05 | 0.00 | 9.31 | 0.65 | 0.61 | 7.26 | 2352535.25 | 135780.75 | 1443936.75 | 984545.25 | 0.27 | 0.27 | 0.63 | 4 |
| **NDP** | C65Y | 0.00 | 0.00 | 0.00 | 0.00 | 107.22 | 179.56 | 0.01 | 0.13 | 1865629.75 | 143485.75 | 25169.5 | 19148.5 | 0.00 | 0.00 | 0.00 | 5 |
| **NDP** | R115L | 0.58 | 0.83 | 0.07 | 0.09 | 11.75 | 10.65 | 0.72 | 7.81 | 1847754.25 | 136105.25 | 1324357.75 | 1065033.75 | 0.25 | 0.25 | 0.70 | 6 |
| **TSPAN12** | D127_  M128dup | 0.59 | 0.58 | 0.01 | 0.07 | 0.95 | 11.73 | 0.87 | 7.40 | 1388053 | 125776 | 1203315.5 | 935398.5 | -0.01 | 0.01 | 0.58 | 44 |
| **TSPAN12** | L245P | 0.11 | 0.09 | 0.02 | 0.01 | 18.18 | 7.38 | 0.41 | 3.49 | 1851417.75 | 128475.5 | 762079.5 | 448211.75 | -0.02 | 0.02 | 0.10 | 45 |
| **TSPAN12** | V162I | 0.74 | 0.91 | 0.08 | 0.04 | 11.28 | 4.27 | 1.01 | 10.13 | 1982987.5 | 104091.75 | 2011889.5 | 1052159 | 0.17 | 0.17 | 0.83 | 46 |
| **FZD4** | Y58C | 0.20 | 0.09 | 0.02 | 0.01 | 9.34 | 6.37 | 0.32 | 1.47 | 1852758.5 | 103036 | 601804.25 | 151601.25 | -0.10 | 0.10 | 0.14 | 84 |
| **FZD4** | M105V | 0.75 | 0.73 | 0.06 | 0.04 | 8.10 | 5.02 | 1.19 | 10.50 | 1931051.25 | 76258.75 | 2303299.75 | 802746.5 | -0.02 | 0.02 | 0.74 | 85 |
| **FZD4** | I114T | 0.61 | 0.57 | 0.06 | 0.03 | 10.02 | 5.30 | 0.97 | 8.18 | 1947717.5 | 89361.5 | 1884411.5 | 730445.5 | -0.04 | 0.04 | 0.59 | 86 |
| **LRP5** | D424N | 0.13 | 0.06 | 0.01 | 0.01 | 6.02 | 18.94 | 0.12 | 0.73 | 2266650.5 | 158185 | 264757.25 | 116127.25 | -0.07 | 0.07 | 0.10 | 124 |
| **LRP5** | T535M | 0.26 | 0.21 | 0.02 | 0.02 | 9.60 | 10.48 | 0.19 | 2.22 | 2305652.25 | 201504.75 | 451918 | 451498.75 | -0.04 | 0.04 | 0.23 | 125 |
| **LRP5** | E1293K | 0.77 | 0.72 | 0.07 | 0.04 | 8.67 | 4.97 | 0.51 | 7.13 | 2056159.75 | 151282 | 1059628.75 | 1083608 | -0.05 | 0.05 | 0.74 | 126 |

**Table S5. Comparison of variant-specific relative transcriptional activity in the presence and absence of TSPAN12**

| **Plate** | **Gene** | **Variant** | **Expression**  **order** | **Mean**  **Relative**  **activity**  **TSPAN12**  **plus** | **Mean**  **Relative**  **activity**  **TSPAN12**  **minus** | **SD**  **Relative**  **Activity**  **TSPAN12**  **plus** | **SD**  **Relative**  **Activity**  **TSPAN12**  **minus** | **CV**  **Relative**  **Activity**  **Percent**  **TSPAN12**  **plus** | **CV**  **Relative**  **Activity**  **Percent**  **TSPAN12**  **minus** | **Mean**  **Nluc**  **Fluc**  **TSPAN12**  **plus** | **Mean**  **Nluc**  **Fluc**  **TSPAN12**  **minus** | **Mean**  **Fluc**  **TSPAN12**  **plus** | **Mean**  **Fluc**  **TSPAN12**  **minus** | **Mean**  **Nluc**  **TSPAN12**  **plus** | **Mean**  **Nluc**  **TSPAN12**  **minus** | **Delta**  **Minus**  **plus** | **Ratio**  **Minus**  **Over**  **plus** | **Percent**  **Change**  **Minus**  **Vs**  **plus** |
| --- | --- | --- | --- | --- | --- | --- | --- | --- | --- | --- | --- | --- | --- | --- | --- | --- | --- | --- |
| **A** | NDP | I18K | 4.00 | 0.23 | 0.07 | 0.03 | 0.00 | 10.84 | 6.29 | 2.06 | 0.71 | 112247.50 | 95809.00 | 231991.75 | 67976.75 | -0.16 | 0.30 | -69.92 |
| **A** | NDP | R38C | 5.00 | 0.69 | 0.23 | 0.01 | 0.01 | 2.08 | 4.95 | 5.81 | 2.04 | 122823.00 | 91074.00 | 714376.00 | 186064.75 | -0.46 | 0.34 | -66.44 |
| **A** | NDP | K54N | 6.00 | 0.58 | 0.15 | 0.04 | 0.02 | 6.02 | 15.18 | 4.92 | 1.34 | 101032.00 | 108616.00 | 497019.75 | 144157.50 | -0.43 | 0.25 | -74.81 |
| **A** | NDP | C65Y | 7.00 | 0.00 | 0.00 | 0.00 | 0.00 | 48.47 | 56.28 | 0.11 | 0.11 | 112419.00 | 97502.25 | 11762.25 | 10361.75 | 0.00 | 1.01 | -0.74 |
| **A** | NDP | R97P | 8.00 | 0.00 | 0.00 | 0.00 | 0.00 | 251.41 | 47.26 | 0.12 | 0.11 | 113227.75 | 110740.25 | 13454.75 | 11952.75 | 0.00 | 1.73 | -72.68 |
| **A** | NDP | R115L | 9.00 | 0.62 | 0.16 | 0.03 | 0.02 | 5.26 | 14.39 | 5.26 | 1.45 | 128504.50 | 122428.50 | 676488.25 | 177829.00 | -0.46 | 0.26 | -74.23 |
| **A** | NDP | C126G | 10.00 | 0.01 | 0.00 | 0.00 | 0.00 | 16.82 | 420.22 | 0.19 | 0.13 | 111862.25 | 105312.25 | 21309.50 | 14053.75 | -0.01 | 0.03 | -96.94 |
| **A** | NDP | G20R | 11.00 | 0.92 | 0.28 | 0.05 | 0.02 | 5.85 | 6.80 | 7.71 | 2.45 | 115335.00 | 119126.50 | 890931.25 | 293198.75 | -0.64 | 0.31 | -69.39 |
| **B** | FZD4 | Y58C | 84.00 | 0.12 | 0.00 | 0.01 | 0.00 | 4.80 | 35.18 | 1.01 | 0.21 | 115710.25 | 118408.50 | 116295.25 | 24749.25 | -0.11 | 0.02 | -97.64 |
| **B** | FZD4 | H69Y | 85.00 | 1.05 | 0.25 | 0.05 | 0.02 | 4.68 | 7.97 | 7.64 | 1.97 | 127580.25 | 132266.25 | 977158.00 | 259916.50 | -0.80 | 0.24 | -76.16 |
| **B** | FZD4 | G89C | 86.00 | 0.72 | 0.08 | 0.08 | 0.02 | 10.68 | 20.37 | 5.26 | 0.74 | 151029.00 | 127720.75 | 795857.25 | 94835.25 | -0.64 | 0.11 | -89.17 |
| **B** | FZD4 | M105V | 87.00 | 1.16 | 0.02 | 0.10 | 0.00 | 8.83 | 20.80 | 8.41 | 0.33 | 118682.00 | 127917.75 | 998033.25 | 42209.50 | -1.14 | 0.02 | -98.29 |
| **B** | FZD4 | I114T | 88.00 | 0.68 | 0.00 | 0.04 | 0.00 | 5.23 | 209.71 | 5.03 | 0.20 | 150188.25 | 136393.75 | 754125.50 | 26813.75 | -0.68 | 0.00 | -99.82 |
| **B** | FZD4 | R127H | 89.00 | 1.28 | 0.31 | 0.07 | 0.04 | 5.17 | 12.46 | 9.30 | 2.40 | 131576.25 | 124324.50 | 1223823.75 | 297277.25 | -0.97 | 0.24 | -75.78 |
| **B** | FZD4 | N144H | 90.00 | 1.01 | 0.40 | 0.08 | 0.01 | 8.38 | 2.34 | 7.37 | 3.02 | 126044.50 | 115443.25 | 922021.75 | 348272.50 | -0.61 | 0.39 | -60.62 |
| **B** | FZD4 | W226C | 91.00 | 0.90 | 0.17 | 0.05 | 0.01 | 6.01 | 8.24 | 6.59 | 1.41 | 133827.00 | 120091.25 | 885385.50 | 168659.00 | -0.73 | 0.19 | -81.01 |
| **B** | FZD4 | G488D | 92.00 | -0.01 | -0.01 | 0.00 | 0.00 | 46.20 | 33.67 | 0.14 | 0.10 | 102881.50 | 118902.00 | 14396.50 | 11557.25 | -0.01 | 1.88 | -88.40 |
| **C** | FZD4 | Y211H | 172.00 | 0.95 | 0.42 | 0.07 | 0.03 | 7.79 | 6.66 | 9.47 | 4.41 | 137310.00 | 79906.75 | 1298016.00 | 352159.00 | -0.53 | 0.44 | -55.52 |
| **C** | FZD4 | G530E | 173.00 | 1.05 | 0.30 | 0.11 | 0.02 | 10.74 | 5.06 | 10.42 | 3.24 | 126390.00 | 120031.00 | 1316779.25 | 388686.75 | -0.75 | 0.29 | -71.32 |
| **D** | LRP5 | D424N | 204.00 | 0.07 | 0.00 | 0.01 | 0.01 | 7.28 | 351.31 | 1.80 | 0.45 | 108417.25 | 76350.00 | 195421.25 | 32055.00 | -0.07 | -0.03 | -102.98 |
| **D** | LRP5 | T535M | 205.00 | 0.36 | 0.04 | 0.01 | 0.01 | 3.29 | 17.24 | 7.29 | 1.27 | 65122.50 | 78279.25 | 475525.00 | 99078.00 | -0.32 | 0.11 | -88.58 |
| **D** | LRP5 | E1293K | 206.00 | 0.74 | 0.18 | 0.04 | 0.01 | 6.08 | 5.55 | 14.39 | 3.82 | 94798.25 | 62692.00 | 1369475.25 | 239251.25 | -0.56 | 0.24 | -76.01 |

**Table S7. ROC performance and pairwise comparisons of QPLA and in silico prediction tools for Group A versus Group C variants**

| **Method** | **N** | **AUC** | **95% CI** | **DeLong P vs QPLA** |
| --- | --- | --- | --- | --- |
| **QPLA** | 36 | 0.969 | 0.924–1.000 |  |
| **AlphaMissense** | 34 | 0.808 | 0.651–0.966 | 0.0607 |
| **CADD** | 34 | 0.748 | 0.563–0.933 | 0.0122 |
| **REVEL** | 34 | 0.731 | 0.560–0.903 | 0.0056 |
| **PolyPhen2** | 34 | 0.729 | 0.547–0.911 | 0.0112 |
| **SIFT** | 34 | 0.696 | 0.517–0.875 | 0.0021 |
| **M-CAP** | 33 | 0.653 | 0.457–0.848 | 0.0026 |
| **GERP++** | 34 | 0.658 | 0.475–0.842 | 0.0017 |

Group A variants were defined as the positive class and Group C variants as the negative class. Group B variants were excluded. Pairwise comparisons between QPLA and each in silico prediction tool were restricted to variants for which both scores were available and were performed using DeLong's test. Because of missing prediction scores, the number of variants included in the paired analyses differed among prediction tools.
